# Associations of the *rs28934602* Genetic Variant with Severe Holocarboxylase Synthetase Deficiency, Gut Microbiota Metabolism, and Clinical Traits in the Pukapukan Community of Auckland

**DOI:** 10.64898/2026.12.22.26371286

**Authors:** Rachel R. Dickerson, Callum Wilson, Stephane E. Castel, Jaye Moors, Olivia A Gray, Anne-Katrin Emde, Melissa Hendershott, Sarah LeBaron von Baeyer, Laura Yerges-Armstrong, Anh D. Moss, Blake Rushing, Megan Leask, Nuku Rapana, Mohanraj Krishnan, Tony R. Merriman

## Abstract

Holocarboxylase synthetase (HLCS) deficiency is a rare autosomal recessive disorder of biotin metabolism that can be fatal in newborns without specialized care. Although generally treatable with biotin supplementation, certain forms respond less completely to biotin treatment. Following recent case reports in infants of Pukapukan ancestry from the Cook Islands, we assessed the minor allele frequency (MAF) of the *rs28934602* G p.Leu363Arg minor allele, previously associated with severe HLCS deficiency, among 3,106 genomes in individuals with self-identified Pukapukan and or other Māori and Pacific (Polynesian) ancestry living in Aotearoa New Zealand. The highest MAF was observed among individuals with Pukapukan ancestry (MAF = 0.038), considerably exceeding that of other tested Māori and Pacific groups. Untargeted metabolomics profiling identified 55 metabolites that differed in abundance between *rs28934602* carriers and non-carriers. These included p-cresol glucuronide (HMDB0011686), beta-hydroxyisovaleroylcarnitine (HMDB0061640), and phenylacetylcarnitine (HMDB0341372), all metabolites associated with gut microbial amino acid catabolism. Beta-hydroxyisovaleroylcarnitine is included in newborn screening for HLCS deficiency, though current screening does not distinguish between HLCS forms. Heterozygous carriers also exhibited higher triglyceride index, HbA1C, fasting glucose, and estimated glomerular filtration rate (eGFR) alongside a lower prevalence of gout. Associations with metabolic and renal traits may be mediated by several metabolites including beta-hydroxyisovalerate and phenylacetylglutamine. These findings demonstrate enrichment of the minor allele of *rs28934602*, a variant associated with severe HLCS deficiency, among individuals of Pukapukan ancestry and suggest potential links between the variant, gut microbiota-associated metabolism and clinical traits.

## 1. Introduction

Holocarboxylase synthetase (HLCS) deficiency (OMIM 253270) is a rare autosomal recessive disorder of biotin metabolism linked to 299 pathogenic or likely pathogenic germline variants^1^ and affecting approximately 1 in 200,000 live births worldwide^2^. Prevalence varies substantially across populations, with the highest recorded rates in the Faroe Islands where the disorder affects approximately 1 in 10,000 live births^3^. The HLCS enzyme catalyzes the covalent binding of biotin to four biotin-dependent carboxylases essential for metabolic processes including long chain fatty acid biosynthesis and oxidation, gluconeogenesis, lipogenesis, neurotransmitter synthesis and insulin secretion, odd chain fatty acid oxidation, and amino acid catabolism^4,5^. HLCS deficiency typically presents during infancy with metabolic acidosis, lethargy, hypotonia, convulsions, and dermatitis. Without timely diagnosis and treatment, affected infants can progress to coma and death^6^.

HLCS deficiency is commonly detected through newborn metabolic screening by identifying abnormal acylcarnitine profiles^2,7^. Standard treatment involves high-dose biotin supplementation (typically 10-20 mg/day^8^), which is generally effective as most pathogenic variants disrupt the biotin binding domain of the HLCS. However, treatment response varies by genotype. The *rs28934602* (hg38: c.647T>G, p.Leu363Arg) missense variant lies outside the biotin binding domain and impairs HLCS protein stability rather than directly disrupting biotin binding^8^. Notably, individuals homozygous for the *rs28934602* minor allele have demonstrated poor responses to pharmacological biotin supplementation and are at increased risk of fatal outcomes due to HLCS deficiency^8,9^.

To date, eleven homozygous cases for the *rs28934602* minor allele have been reported in the published literature, all among individuals of Samoan or Cook Island Māori ancestry^8–12^.

Nine reported cases are unrelated, and two individuals are siblings^12^. More recently, two cases of HLCS deficiency were identified in infants with ancestry from Pukapuka, Cook Islands (Wilson et al., 2026). Although these individuals were not genotyped, their limited response to pharmacological doses of biotin prompted interest in the prevalence of the *rs28934602* minor allele in the Pukapukan community and more broadly across Indigenous Māori (Aotearoa New Zealand and Cook Islands) and Pacific populations. Recent studies have increasingly highlighted the potential phenotypic effects among heterozygous carriers of variants in genes traditionally associated with recessive Mendelian disorders^13–16^, particularly among Pacific populations^17^.

Given the central role of HLCS in biotin-dependent metabolism, we hypothesized that heterozygosity for *rs28934602* may be associated with measurable metabolic effects.

## 2. Methods

### 2.1 Study Participants

Two pre-existing cohorts of individuals recruited in Aotearoa New Zealand (NZ) for studies of metabolic diseases were enrolled. The first cohort, known collectively as the Genetics of Gout, Diabetes, and Kidney disease (GoGDK) cohort, was recruited from 2006 to 2019 for studies focused on gout, diabetes, and chronic kidney disease and included 2,807 individuals aged ≥16 years who self-identified as having NZ Māori (n=1,222), Samoan (n=519), Cook Island (CI) Māori (n=239), Tongan (n=237), Pukapukan (n=85), Niuean (n=70), Tuvaluan (n=15), Tokelauan (n=6), Fijian (n=2) or Tahitian (n=2) ancestry, as well as individuals who self-identified as having ancestries from multiple Polynesian islands (n=410)^18,19^. Ethical approval for this cohort was obtained from the Health and Disability Ethics Committees (NZ Ministry of Health) (Refs: MEC/05/10/130; MEC/10/09/092; MEC11/04/036). The second cohort was recruited in 2023 specifically from the Pukapukan Community of Auckland and includes individuals aged ≥18 years with self-identified Pukapukan ancestry (n=299). This manuscript focuses on the 85 individuals of Pukapukan ancestry in the GoGDK cohort and the 299 individuals from the 2023 cohort, bringing the total included individuals with self-reported Pukapukan ancestry to 384 (**Table 1**). Ethical approval was obtained from the University of Otago Human Ethics Committee (Ref: H22/112).

### 2.2 DNA sequencing and variant calling

DNA from the Pukapukan cohort was extracted from whole blood samples and shipped to Psomagen, Inc. for library preparation and sequencing. Both high-pass and mid-pass sequencing was utilized, as described in Emde et al.^20^ One hundred high-pass libraries were prepared using TruSeq PCR-Free (350 bp) kits and sequenced at a target coverage of 30x per sample. Mid-pass libraries were prepared for the remaining samples using plexWell LP384 kits and sequenced targeting an average of 16Gb per sample, yielding a mean deduplicated coverage of 5x per sample. Sequencing was performed on NovaSeq 6000 instruments with 2×151bp reads. Read alignment was performed using BWA v0.7.15^21^, duplicate removal using Picard 2.21.4^22^ and base quality score recalibration with GATK 4.1.4.0^23^. Variant calling was performed using HaplotypeCaller (GATK 4.1.4.0)^23^. Joint genotyping was performed using Joint Genotyper (GATK 4.2.0.0^23^) together with 100 individuals of Indigenous Māori and Pacific ancestry who were sequenced at 30x using Truseq PCR-free, 10 at >12x with Illumina DNA Prep on NovaSeq 6000 and 224 mid-pass genomes (plexWell at ∼3.5x average coverage). All variants with GQ ≤ 17 were filtered (set to missing) and imputation was performed within the cohort using Beagle v5.1^24^. In the first pass, we only imputed genotypes of variants in ‘Genome in a Bottle’ high-confidence regions, ensuring high quality imputation within this stricter set ^25^. After fixing these genotypes, we added variants outside high-confidence regions and imputed these as well to generate a genome-wide imputed call set^20^. Variant call files were generated using HAIL v0.2 ^26^. Details of DNA sequencing and variant calling for other included cohorts have been previously described elsewhere^20,27–29^

### 2.3 Metabolomics

A total of 260 dried blood spot samples collected as part of the 2023 study with the Pukapukan Community of Auckland were submitted to Metabolon for untargeted metabolomic profiling. Metabolomic sample preparation, analytical procedures, and quality-control measures were performed using Metabolon’s established platform, as previously described^30^. Samples were prepared using the automated MicroLab STAR® system (Hamilton Company), with proteins precipitated using methanol and removed by centrifugation. Pooled matrix samples, process blanks and recovery standards were analyzed alongside experimental samples to monitor technical and process variability, with quality-control samples distributed throughout the analytical run. Metabolites were analyzed using complementary reverse-phase (RP) and hydrophilic interaction liquid chromatography (HILIC) coupled to ultrahigh-performance liquid chromatography–tandem mass spectrometry (UPLC–MS/MS) with positive- and negative-mode electrospray ionization. Raw mass spectrometry data were extracted, peak-identified and quality-control processed using Metabolon-developed software. Metabolites were identified by comparison with Metabolon’s reference library based on retention index, accurate mass-to-charge ratio (*m/z*; within ±10 ppm) and MS/MS fragmentation patterns. Features without an authenticated reference standard were retained as structurally unidentified metabolites based on their reproducible chromatographic and mass spectral characteristics. Metabolon performed additional quality-control and curation to identify and remove system artifacts, background noise, misidentifications and integration errors. Metabolites were quantified by peak area, and data from analyses spanning multiple instrument run days were normalized using Metabolon’s block-correction procedure to account for inter-day instrument variability. The resulting dataset comprised 1,065 biochemical features, including 913 identified compounds and 152 structurally unidentified features.

### 2.4 Minor Allele Frequency of rs28934602

Allele and genotype frequencies of *rs28934602* were calculated using PLINK 2.0^31^ for the Pukapukan and GoGDK cohorts (stratified by self-identified ancestry) along with the gnomAD reference population (v4.1.2)^29^ (n=76,101), the Ma’i ‘u’u French Polynesian Cohort (n = 1,043)^27^, and the TOPMed Samoan Study cohort (n=1,285)^28^. To characterize the distribution of other potentially relevant variants of HLCS in our study population, we screened participant genetic data for 408 single-nucleotide variants (SNVs) classified in ClinVar as pathogenic (n=43), likely pathogenic (n=71), or of uncertain clinical significance (n=311)^1^. Variant pathogenicity was based on the ClinVar classification available at the time of analysis. Of these 408 variants, only 17 SNVs classified as being of uncertain significance, in addition to *rs28934602*, had a minor allele count (MAC) greater than 0. MAFs for these 18 SNVs were subsequently calculated within each ancestry-stratified group using PLINK2.0^31^ (**Supplementary Figure 2**).

### 2.5 Metabolomic Abundance Comparison and Metabolic Pathway Analysis

The 260 individuals from the 2023 study of the Pukapukan Community of Auckland with available metabolomic data were stratified by *rs28934602* genotype into carriers (n=22) and non-carriers (n=238) of the minor allele. Standardized linear models were fitted using R (v4.5.1)^32^ adjusting for age, sex and age², to compare the log-transformed abundances of 875 compounds of known identity between genotype groups. p-values were adjusted for multiple testing using the Benjamini-Hochberg (BH) method to obtain q-values^33^. Effect sizes (β) for each metabolite were calculated using the parameters (v0.22.0) R package^34^.

Metabolic pathway enrichment analysis was performed using the Pathway Analysis module of MetaboAnalyst (v6.0)^35^. Metabolites meeting the prespecified criteria of BH-adjusted q < 0.05 and |β| ≥ 0.05 were included in the analysis. Identified metabolites were submitted using their Human Metabolome Database (HMDB) identifiers and ranked according to their order in the input list. Pathway enrichment analysis was performed using the Small Molecule Pathway Database (SMPDB) as the pathway reference, with the top 10% of ranked metabolites considered and pathway sets restricted to those containing at least two metabolites. Enrichment significance was assessed against a permutation-derived null distribution to identify pathways over-represented among the selected metabolites. The enrichment ratio was calculated as the number of observed metabolite hits divided by the expected number of hits for each pathway.

### 2.6 Genomic Data Filtering and Phenotype Modeling

To investigate phenotypic associations with heterozygosity for *rs28934602*, we compared 18 continuous and 8 categorical phenotypic variables (**Supplementary Table 1**) between heterozygous carriers and homozygous reference individuals (n=3,106). Genomic variants were filtered using PLINK 2.0 based on an inter-variant linkage disequilibrium of *r*² > 0.2, variant call rates (missingness > 0.05), and prevalence (MAF < 0.05)^31^. Principal components (PCs) were calculated using the filtered LD-pruned set in PLINK2.0^31^ and population structure was visualized using the first two PCs in ggplot2^36^ (**Supplementary Figure 1**). The association between *rs28934602* and individual PCs were not included as covariates because *rs28934602* genotype was significantly associated with PCs 1–8 (p<0.05), as assessed using Welch’s *t*-tests (**Supplementary Figure 3**, **Supplementary Table 2**). Phenotypic associations were evaluated using REGENIE (v4.1)^37^, with age, sex, and age² included as fixed-effect covariates. No covariates were included in association modeling of eGFR (using the 2021 CKD-EPI equation^38^) as age and sex are already incorporated into the eGFR equation. Relatedness among participants was accounted for using the whole-genome ridge regression approach implemented in REGENIE (v4.1). Resultant p-values were adjusted for multiple testing using the Benjamini-Hochberg (BH) method to obtain q-values^33^.

### 2.7 Mediation Analysis

Mediation analyses were performed to evaluate the effect of the 55 previously identified significant (q < 0.05 and |β| ≥ 0.05) metabolites on the relationships between *rs28934602* genotype and the four significant (p < 0.05) continuous phenotypic traits (triglyceride index, HbA1c, fasting glucose, and eGFR^38^) identified in the preceding analyses. Analyses were restricted to the 260 individuals from the Pukapukan Community of Auckland 2023 study with complete genotype, phenotype and metabolomic data. Metabolite abundances were log-transformed prior to analysis.

For each metabolite-phenotype combination, mediation analysis was conducted using the R package *mediation* (v4.5.1) ^39^. Two regression models were fitted: (1) A mediator model evaluating the association between *rs28934602* genotype (exposure) and log-transformed metabolite abundance (mediator); and (2) An outcome model evaluating the association between *rs28934602* genotype and the corresponding phenotypic trait (outcome), with metabolite abundance included as an additional explanatory variable. Both models were adjusted for age, sex, and age^2^. Individual PCs were not included as covariates due to significant (p<0.05) associations between *rs28934602* genotype and PC1-8 as assessed using Welch’s *t*-tests, though visualization of mediation analysis with age, sex, age^2^, and PC1-5 as fixed effect covariates is available (**Supplementary Figure 4**).

The mediation framework was used to estimate the average causal mediation effect (ACME), representing the estimated indirect effect of genotype on the phenotypic outcome operating through specified metabolite abundance, and the average direct effect (ADE), representing the estimated effect of genotype on the outcome independent of the specified mediator. The total effect represented the combined direct and indirect effects and the proportion mediated was calculated as the ACME relative to the total effect. Indirect effect P-values were adjusted across all metabolite-phenotype combinations using the BH procedure to obtain q-values^33^. Statistical significance was assessed using a false discovery rate threshold of q < 0.05.

## 3. Results

### 3.1 Minor Allele Frequency of rs28934602

The minor allele of the *rs28934602* variant was not observed in any individuals with Fijian, Niuean, Tahitian, Tokelauan, or Tuvaluan ancestry, although only the Niuean cohort had >50 participants. The highest MAF was observed among individuals with Pukapukan ancestry (MAF = 0.038), followed by those with Multiple Island (MAF = 0.0098), CI Māori (MAF = 0.0063), Samoan (MAF = 0.0058), Tongan (MAF = 0.0042), and NZ Māori (MAF = 0.00041) ancestries (**Figure 1**). The minor allele of the variant was also more frequent in the Pukapukan group compared to gnomAD^29^ (MAF = 6.6×10^−6^) and the TOPMed Samoan Study group^28^ (MAF = 0.0074). All identified variant carriers were heterozygous, with the Pukapukan group exhibiting the highest carrier frequency, corresponding to approximately 1 in 13 individuals.

**Figure 1.**
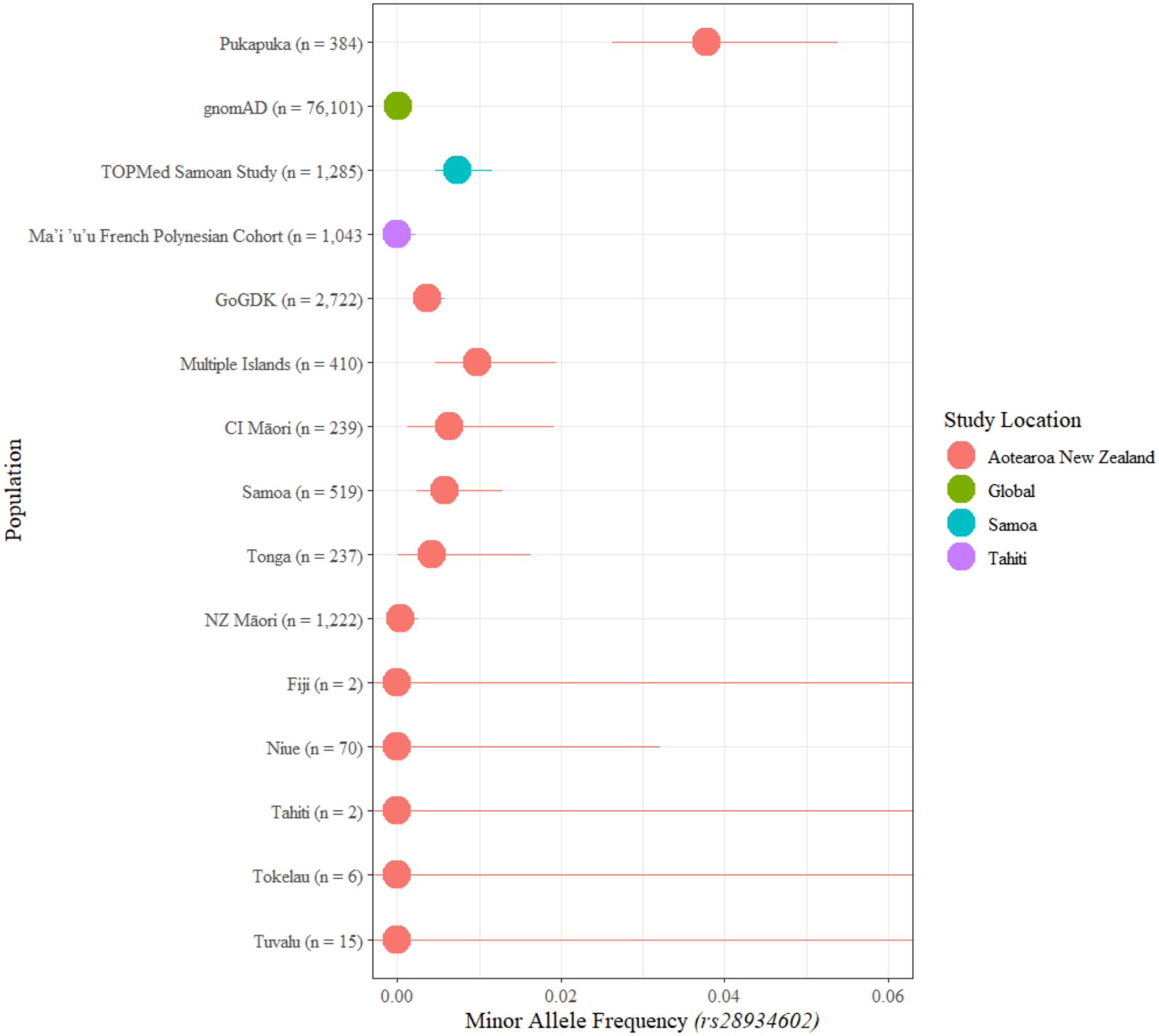
Minor allele frequencies (MAFs) of *rs28934602* in 81,535 individuals, separated by study and self-reported ethnicity. The 384 individuals with self-identified Pukapukan ancestry were removed from the GoGDK group for comparative purposes. Confidence intervals for all groups were calculated using the Agresti-Coull method.

### 3.2 Metabolite Abundance Comparison and Metabolic Pathway Analysis

Generalized linear models identified 55 metabolites out of 260 associated with *rs28934602* genotype, comprising 9 metabolites with decreased abundance (q<0.05 and β≤-0.5) and 46 metabolites with increased abundance (q<0.05 and β≥0.5) in heterozygous G-allele carriers compared to homozygous reference allele individuals (**Figure 2**). q values are resultant from multiple testing correction of p values using the Benjamini-Hochberg method. Among metabolites showing increased abundance, p-cresol glucuronide (HMDB0011686, q=9.4×10^−6^, β=0.95), beta-hydroxyisovaleroylcarnitine (HMDB0061640, q=1.1×10^−4^, β=0.83), and phenylacetylcarnitine (HMDB0341372, q=1.4×10^−4^, β=0.82) showed the strongest associations.

**Figure 2.**
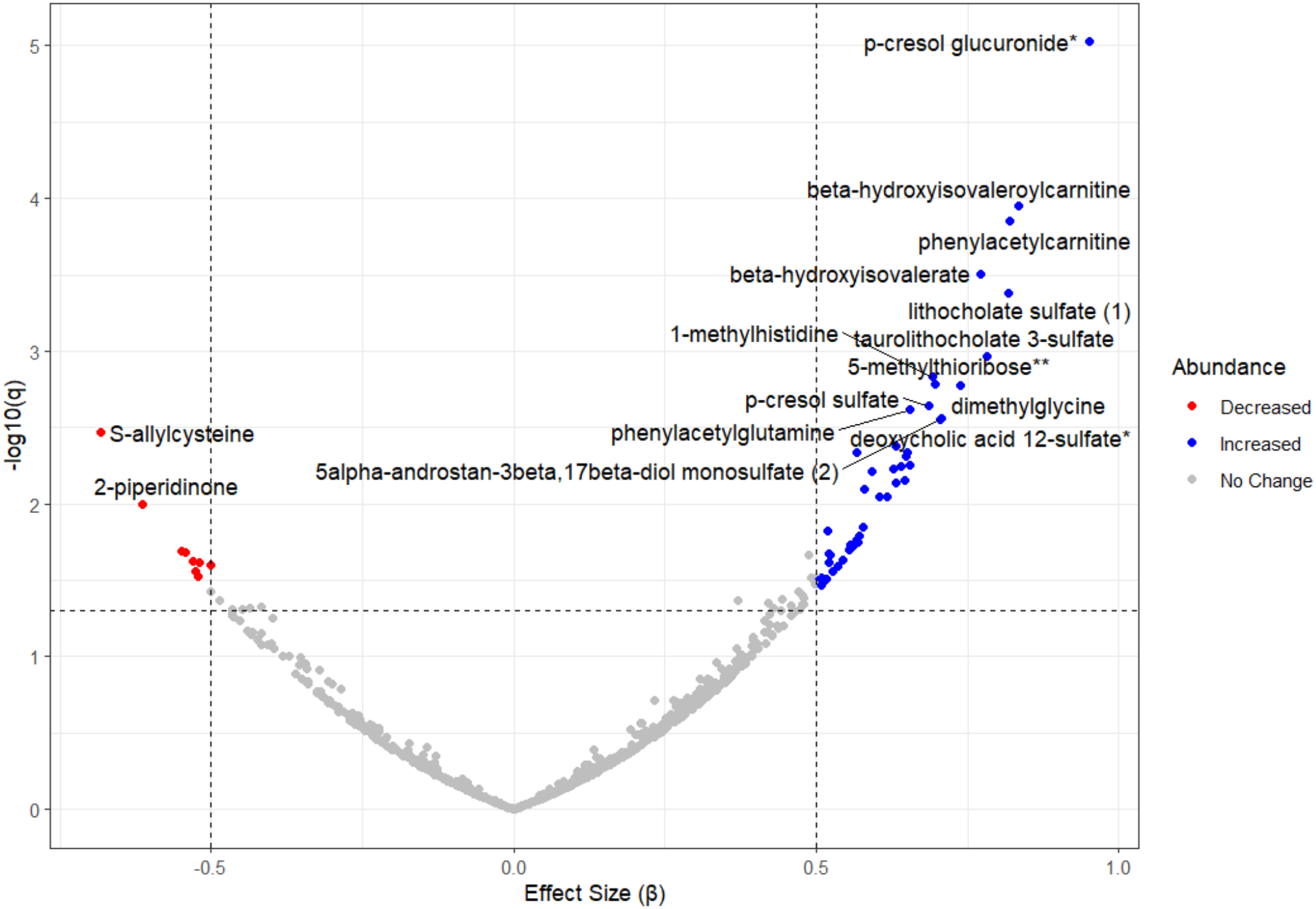
Differential abundance of untargeted metabolite signals between carriers and non-carriers of *rs28934602*. Metabolites are labeled “Increased when generalized linear model BH-adjusted q<0.05 and β≤0.5. Metabolites are labeled “Decreased” when generalized linear model BH-adjusted q<0.05 and β≥-0.5. Full metabolite metadata with raw p-values, BH-adjusted q-values, and β are available in **Supplementary Table 3**.

Pathway enrichment analysis by MetaboAnalyst (v6.0)^35^ identified phenylacetate metabolism as the most enriched pathway based on the 55 genotype-associated metabolites (**Figure 3**). However, this enrichment did not reach statistical significance (p = 0.10), and no pathways met the significance threshold of p < 0.05 (**Supplementary Table 4**).

**Figure 3.**
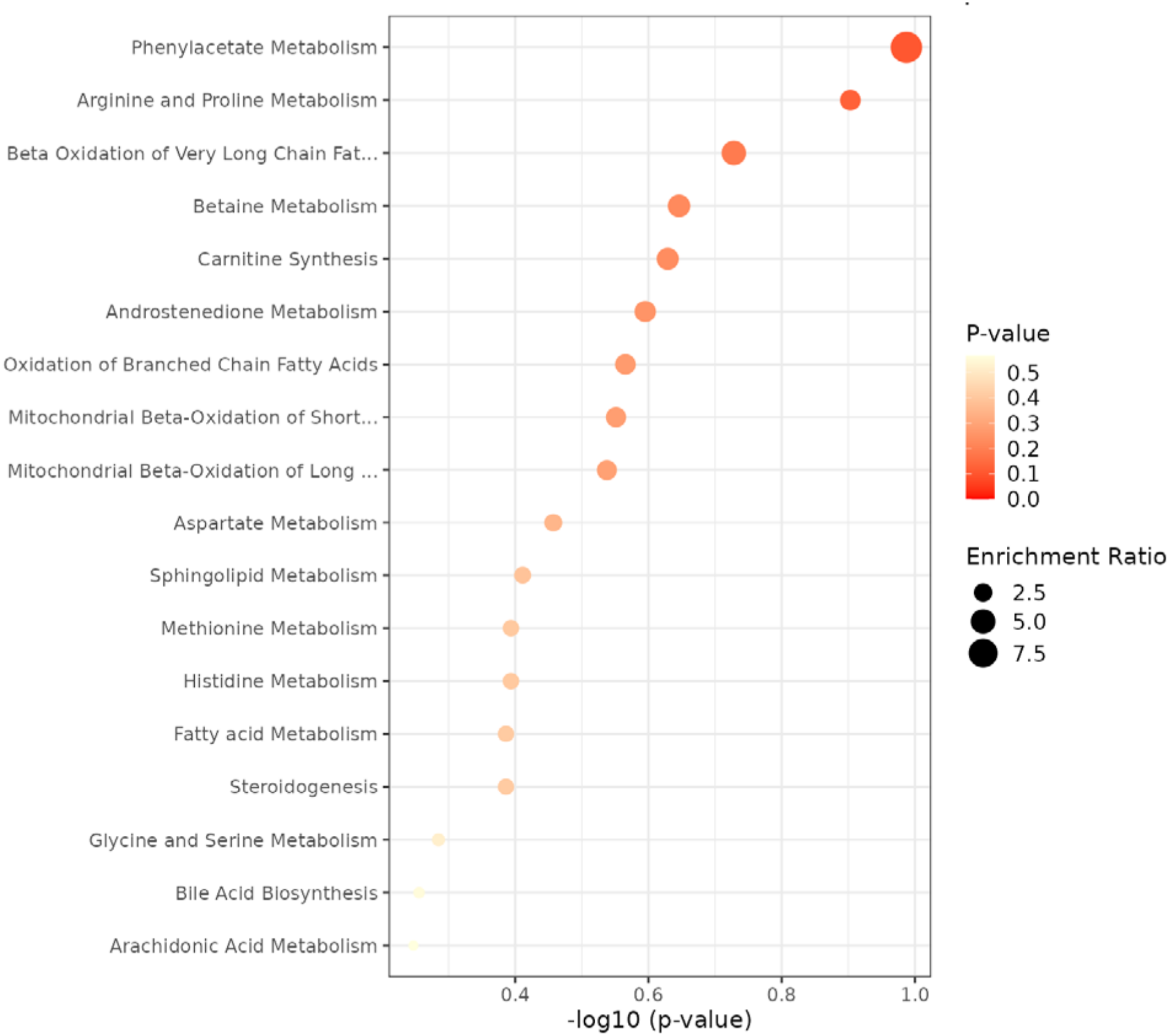
Metabolite pathway enrichment analysis using 55 significant (p<0.05 and |β|≥0.5) metabolites in MetaboAnalyst (v6.0).

### 3.4 Phenotype Modeling

Generalized linear model analysis evaluating associations between *rs28934602* genotype and 26 phenotypes (18 continuous, 8 binary) adjusted for age, sex, and age^2^ identified four significant (q < 0.05) associations in the combined Pukapukan and GoGDK cohort of 3,106 individuals (**Figure 4, Supplementary Table 1**). q values are resultant from multiple testing correction of p values using the Benjamini-Hochberg method. The strongest association was observed with the triglyceride:glucose index^40^ (TyG index; β [95% CI]=5.90 [2.7, 9.1], q=8.3×10^−3^), followed by HbA1c (β [95% CI]=25.51 mmol/mol [10.6, 40.4], q=0.011), fasting glucose (β [95% CI]=6.05 mmol/L [1.8, 10.3], q=0.045), and eGFR calculated using the CKD-EPI 2021 equation^38^ ( β [95% CI]=12.05 mL/min/1.73 m^2^ [3.3, 20.8], q=0.046).

**Figure 4.**
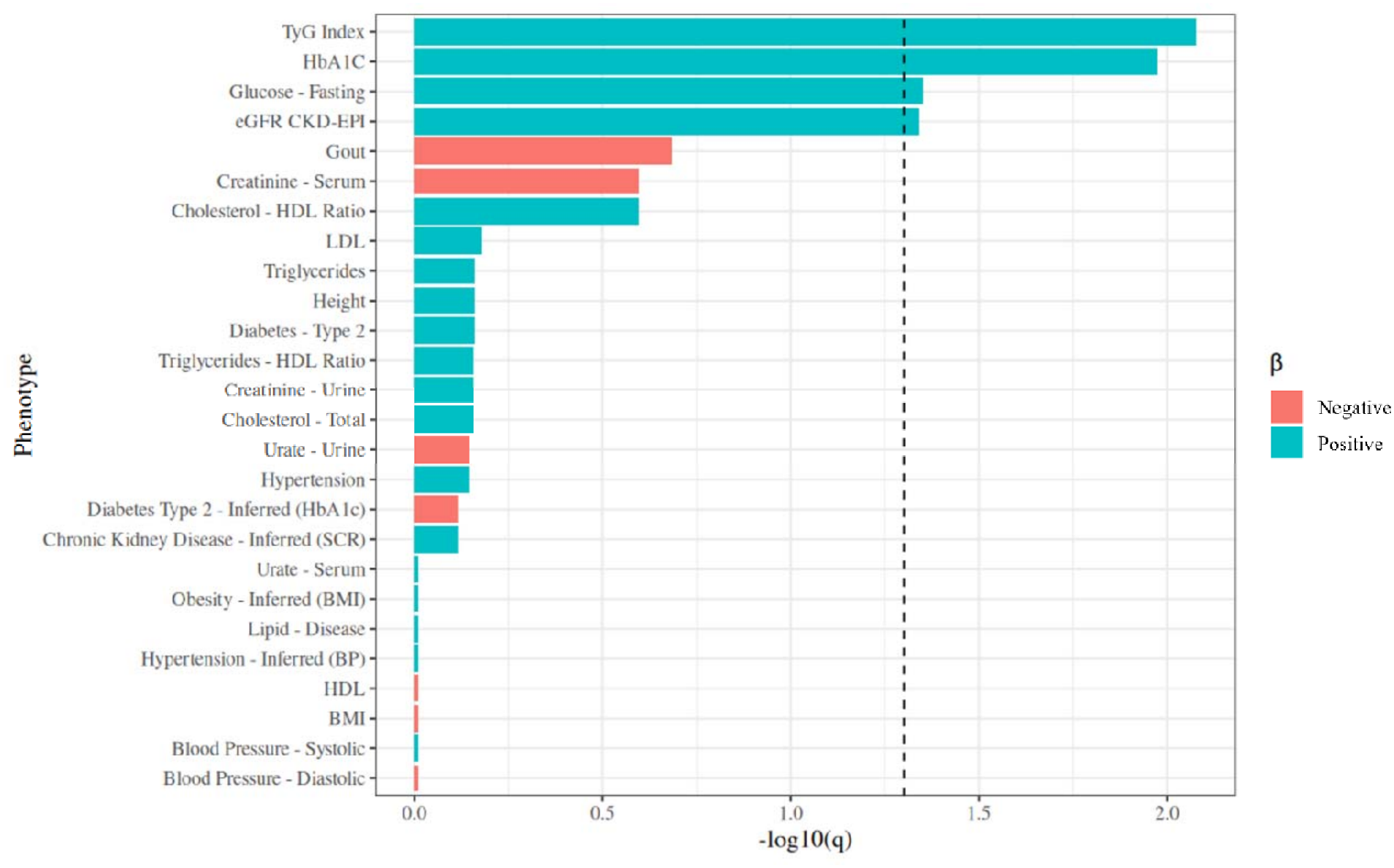
Phenotype association testing between *rs28934602* genotypes with age, sex, and age^2^ as covariates. q values are resultant from multiple testing correction of p values using the Benjamini-Hochberg method. Dashed vertical line indicates significance threshold [-log10(q)=-log10(0.05)]. “Negative” indicates effect size (β) < 0, “Positive” indicates β > 0.

### 3.5 Mediation Analysis

Mediation analysis was performed to investigate the potential indirect effects of the 55 significant (q < 0.05, |β| ≥ 0.5) genotype-associated metabolites on the relationship between *rs28934502* genotype and the four significant continuous phenotypes identified during phenotype association testing: TyG index, HbA1c, fasting glucose, and eGFR (**Figure 5**)^38^. Beta-hydroxyisovalerate, the unbound form of beta-hydroxyisovaleroylcarnitine, showed a significant indirect effect on the association between *rs28934602* genotype and TyG index (q < 0.001, indirect effect = 0.082), fasting glucose (q < 0.001, indirect effect = 0.29, and eGFR (q < 0.001, indirect effect = -3.29). Phenylacetylglutamine, a compound resulting from metabolism of dietary phenylalanine by the gut microbiome^41^, showed a significant indirect effect on the association between *rs28934602* genotype and HbA1c (q < 0.001, indirect effect = 2.66), fasting glucose (q < 0.001, indirect effect = 0.31), and eGFR (q = 0.011, indirect effect = -3.76). Overall, eight mediating metabolites reaching significance (q < 0.05) play roles in amino acid metabolism pathways (beta-hydroxyisovalerate, methylribose, p-cresol sulfate, phenyllacate, 1-methylhistidine, phenylacetylglutamine, 3-indoxyl sulfate, and N-acetylaspartate), three are involved in lipid metabolism (hydroxypregnenolone disulfate, taurocholenate sulfate, and carnitine). Mediating metabolites exhibited positive indirect effects in most phenotype associations, indicating positive contributions by metabolites to *rs28934602* genotype associations with TyG index, HbA1c, and fasting glucose levels. In contrast, all significant indirect effects of metabolites on *rs28934602* genotype association with eGFR were negative, indicating negative contributions by metabolites.

**Figure 5.**
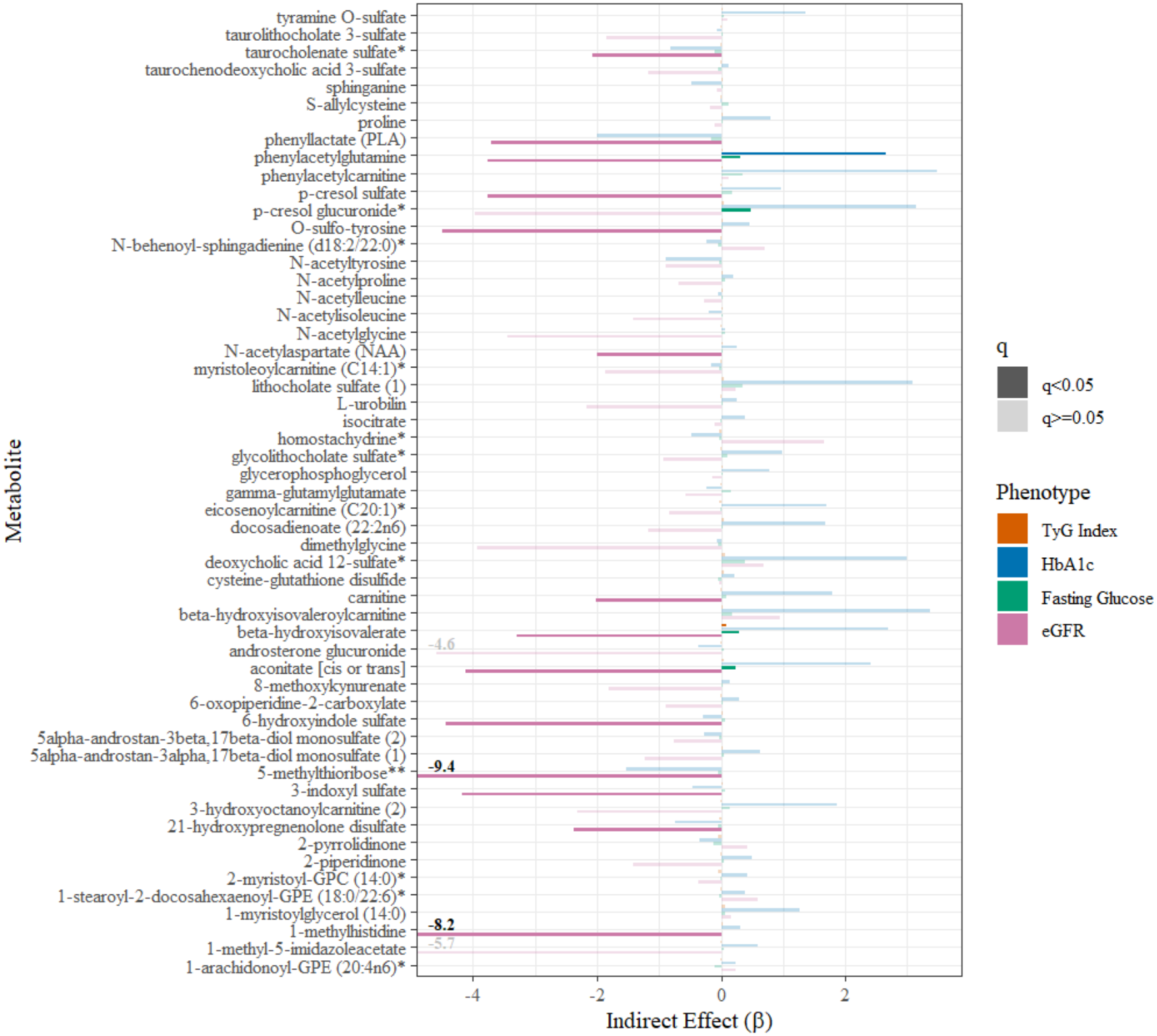
Mediation analysis results assessing the effect of 55 significant (q < 0.05, |β| ≥ 0.5) metabolites on the relationship between *rs28934602* genotype and triglyceride:glucose (TyG) index (orange), HbA1c (blue), fasting glucose (green), and eGFR^38^ (pink). Significant metabolites previously identified via analysis of differential abundance between *rs28934602* genotypes were used as mediators and age, age^2^, and sex were used as covariates. Results with age, age^2^, sex, and PC1-5 as covariates are displayed in **Supplementary Figure 4**. q-values are the result of indirect p-values adjusted for a false discovery rate of 0.05 using the Benjamini-Hochberg method^33^. Full results are available in **Supplementary Table 5**.

## 4. Discussion

Our analyses have shown that risk for severe HLCS deficiency due to the minor allele of *rs28934602* is higher for individuals with Pukapukan ancestry living in Auckland, Aotearoa New Zealand, where 1 in 13 individuals carry one copy of the allele. The minor allele of *rs28934602* appears to be the only pathogenic *HLCS* variant of note in the study cohort of 3,106 individuals with self-identified Māori and/or Pacific ancestry.

Polynesian-specific variants in *CREBRF*, *IFNAR1*, and *CETP*^19,42–44^ are associated with BMI and type 2 diabetes^19^, inborn error of immunity^42,44^, and HDL-C levels^43^. However, it is likely that other globally rare or population-specific variants are present at relatively high MAF among Māori and Pacific communities. Traditional knowledge and archaeological and genetic evidence indicate that the peopling of Polynesia was characterized by serial founder events, allowing for previously rare genetic variants to rise in relative frequency due to random chance^45–47^. These variants may also have become prevalent due to gene flow between populations within Polynesia as well as with groups from East Asia and Melianesia^46^. There is no current evidence for positive selection of these variants in Indigenous Māori and Pacific populations. Therefore, it is more likely that the *rs28934602* variant of *HLCS*, along with other variants at relatively high MAF in Māori and Pacific communities, arose due to genetic drift and gene flow.

Generalized linear modeling of 875 metabolites in a cohort of 260 individuals with self-identified Pukapukan ancestry revealed differential abundance (q<0.05 and |β|≥0.5) of 55 metabolites. Significantly higher levels of metabolites including p-cresol glucuronide (HMDB0011686), beta-hydroxyisovaleroylcarnitine (HMDB0061640), and phenylacetylcarnitine (HMDB0341372) are associated with catabolism of L-tyrosine^48,49^, leucine^50^, and phenylalanine^41^, respectively, in the gut microbiome. Increased abundance of these metabolites may indicate decreased catabolism of these amino acids by biotin-dependent carboxylases in cells, especially as metabolomic analyses did not indicate elevated levels of circulating amino acids in the blood^6^. Individuals who possess even one copy of the *rs28934602* minor allele may experience decreased amino acid catabolism in cells, relying on bacteria in the gut microbiome to carry on this important function. Though not significant (p=0.10), enrichment of the phenylacetate metabolism pathway may also indicate a reliance on alternative methods of amino acid catabolism in individuals heterozygous for *rs28934602*^51^.

Beta-hydroxyisovaleroylcarnitine, associated with the *rs28934602* minor allele, is commonly included in newborn metabolite screenings as elevated levels early in life are commonly associated with biotinidase and multiple carboxylase deficiencies^52,53^. However, p-cresol glucuronide and phenylacetylcarnitine have not previously been associated with biotinidase or multiple carboxylase deficiencies. These metabolites, as well as other significant metabolites, increase our understanding of how the minor allele of *rs28934602* may affect biotin metabolism and related metabolic functions in heterozygous individuals.

The most significant phenotypic associations with *rs28934602* genotype included TyG index, HbA1c, fasting glucose, and eGFR (calculated using the 2021 CKD-EPI equation), with increased markers of diabetes (TyG index, HbA1c, and fasting glucose)and improved renal function (indicated by higher eGFR). Despite the strong association between *rs28934602* genotype and both TyG index and HbA1C, there was no significant association with type 2 diabetes mellitus (T2D), whether self-reported (p=0.29, β=0.40) or inferred from HbA1c (p=0.53, β=-0.35). As these analyses are preliminary, expanding to a larger cohort, such as that currently being recruited in the South Auckland Cook Island Māori community, may strengthen existing associations and reveal new signals.

Mediation analysis identified beta-hydroxyisovalerate as a mediator of effect of *rs28934602* genotype association with TyG index (q < 0.0001, β = 0.081) and fasting glucose (q < 0.0001, β = 0.29). Beta-hydroxyisovalerate and beta-hydroxyisovaleroylcarnitine are closely related intermediates in the leucine metabolism pathway and are both indicative of biotin metabolism status^52,54^. Phenylacetylglutamine was identified as a mediator of *rs28934602* genotype association with fasting glucose (q < 0.001, β = 0.30) and eGFR^38^ (q = 0.011, β = -3.76).

Phenylacetylglutamine and phenylacetylcarnitine are both derived from phenylalanine metabolism by the gut microbiome, indicating a possible excess of phenylalanine in individuals heterozygous at *rs28934602* and increased reliance on the gut microbiome to metabolize this amino acid^41,51,55^.

Severe HLCS associated with *rs28934602* is a current concern of the Pukapukan community due to the high risk of mortality for babies born with two copies of the variant. In addition, it is possible that individuals who are heterozygous for *rs28934602* also experience adverse effects to TyG index, HbA1C, and fasting glucose. The complexity of these effects, including a possible protective effect against CKD (based on eGFR), has yet to be fully understood. The gut microbiome may play a role in mitigation of the effects of the variant, and may similarly protect carriers from developing T2D and CKD despite increased risk factors^56^. Further research with the Pukapukan and other Māori and Pacific communities will be necessary to increase our understanding of how these complex metabolic systems are affected by *rs28934602*.

## Data Availability

All data produced in the present work are contained in the manuscript

## 6. Supplementary Figures

**Supplementary Figure 1.**
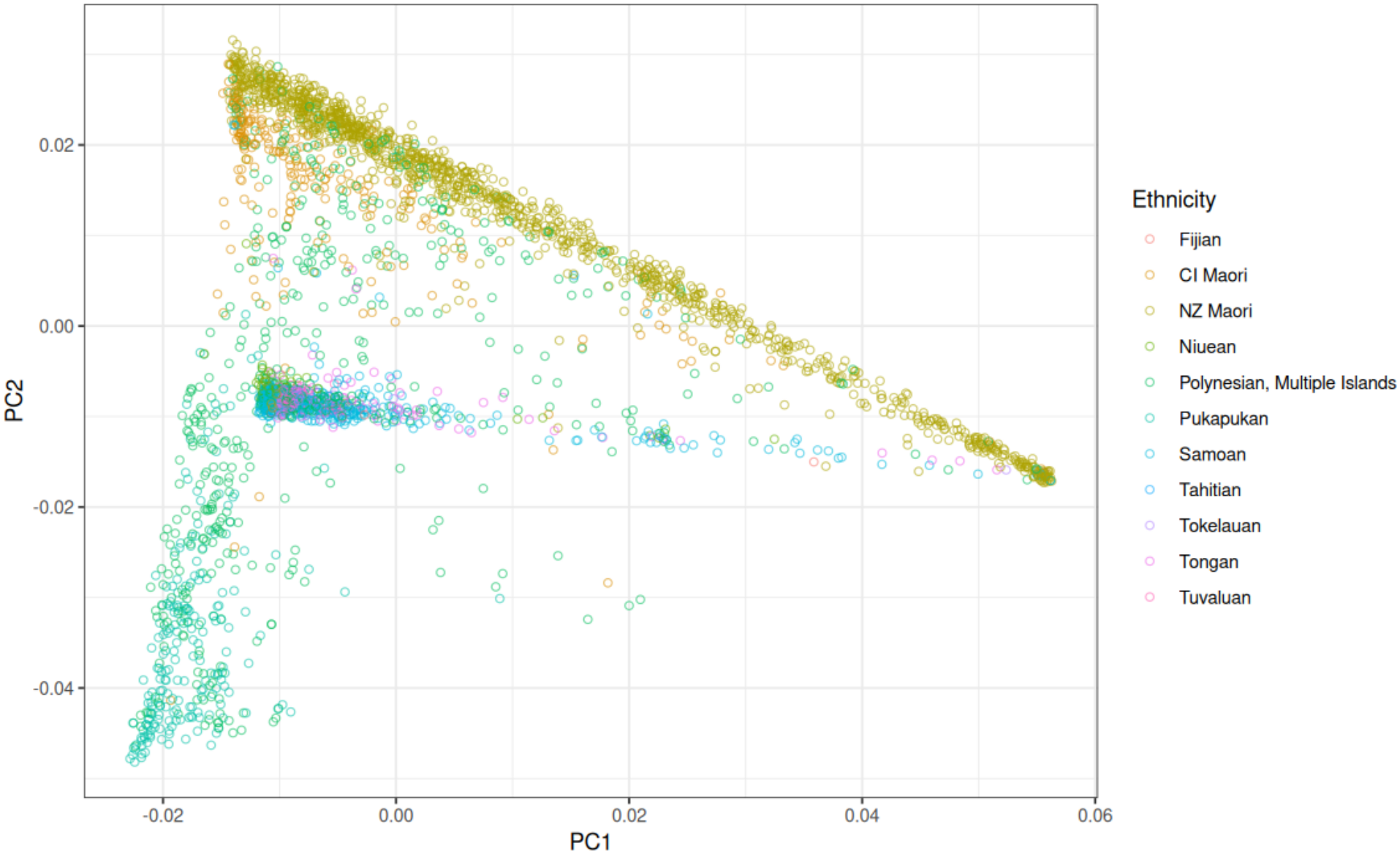
Principal component analysis (PCA) of imputed genotype data from 3106 individuals, colored by self-identified ethnicity.

**Supplementary Figure 2.**
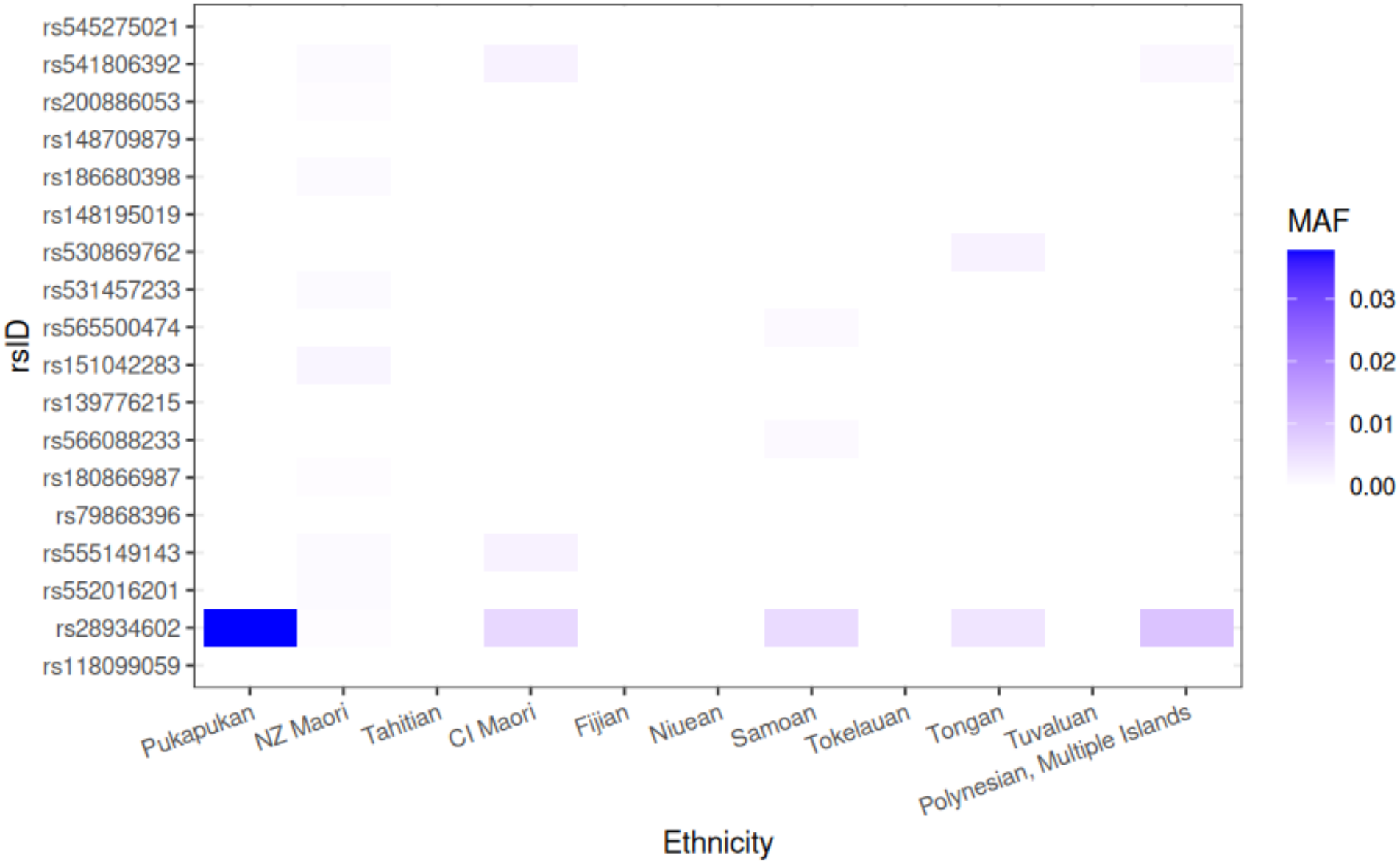
Minor allele frequencies (MAFs) of 18 HLCS SNVs listed in ClinVar (as pathogenic (n=1) or of uncertain significance (n=17)) across groups separated by self-identified ethnicity.

**Supplementary Figure 3.**
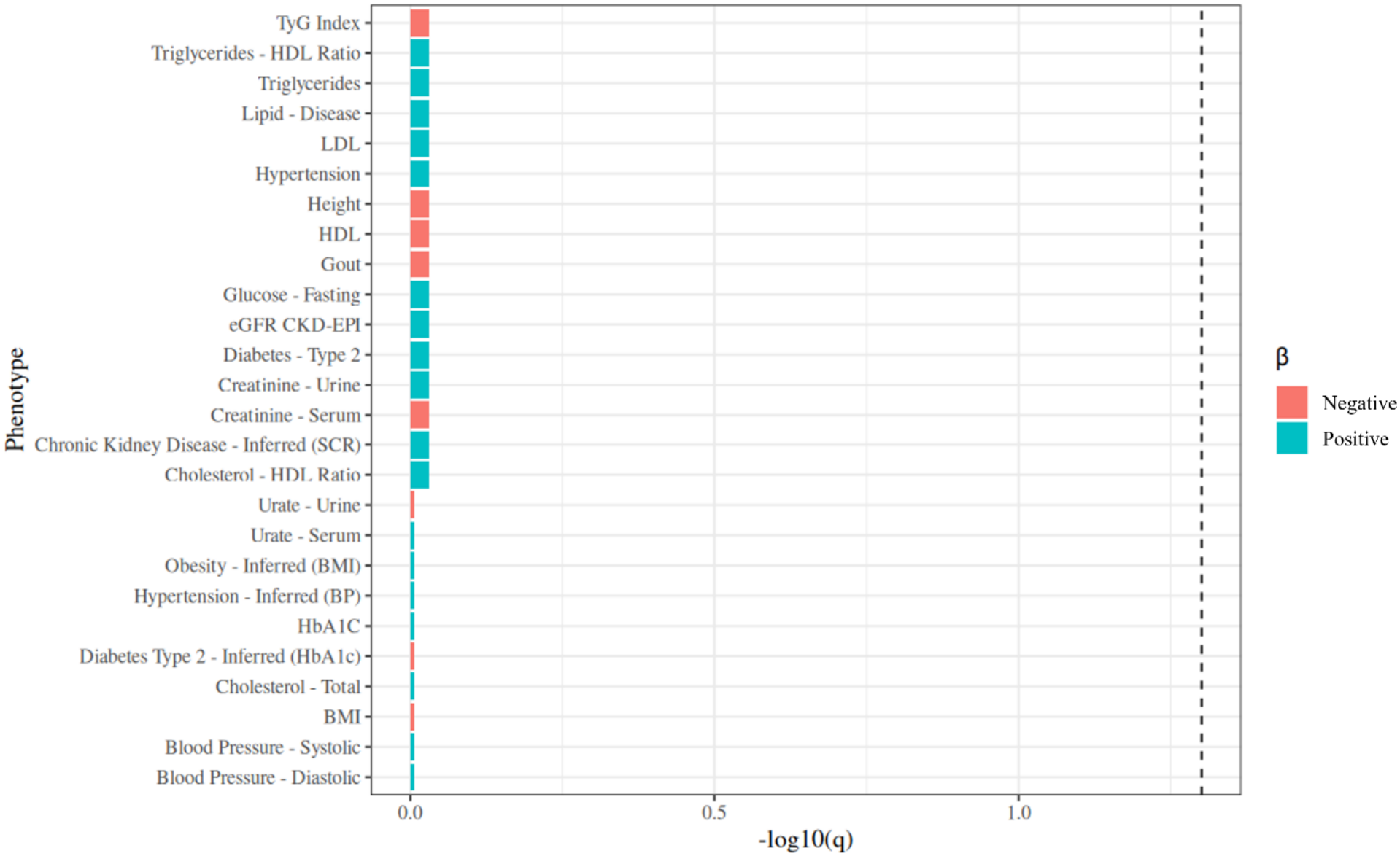
Phenotype association testing between *rs28934602* genotypes with age, sex, age^2^, and principal components (PCs)1-5 as covariates. Dashed vertical line indicates significance threshold [-log10(p)=-log10(0.05)].

**Supplementary Figure 4.**
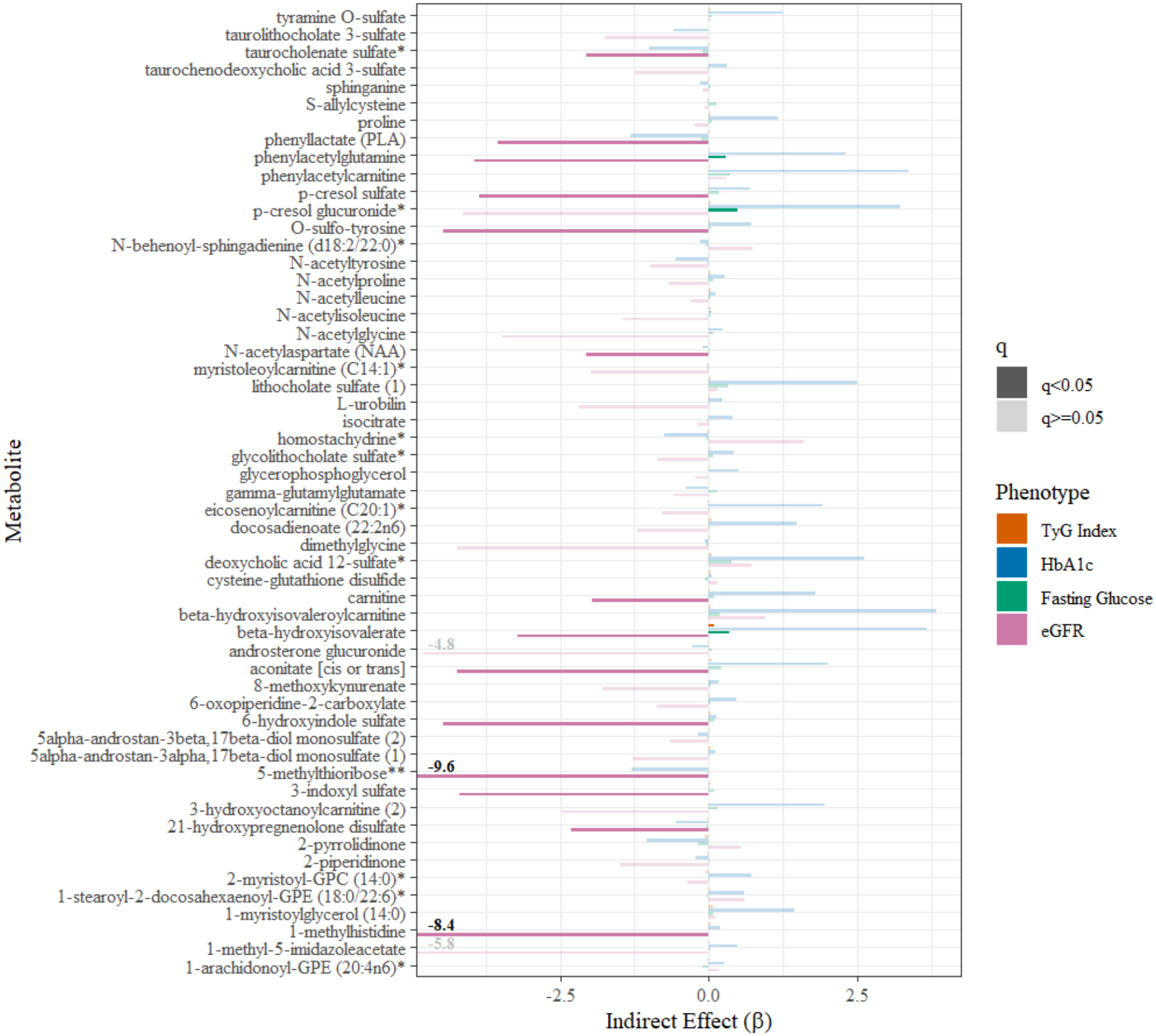
Mediation analysis results assessing the effect of 55 significant (q < 0.05, |β| ≥ 0.5) metabolites on the relationship between *rs28934602* genotype and triglyceride:glucose (TyG) index (orange), HbA1c (blue), fasting glucose (green), and eGFR^38^ (pink). Significant metabolites previously identified via analysis of differential abundance between *rs28934602* genotypes were used as mediators and age, age^2^, sex, and PC1-5 were used as covariates. q-values are the result of indirect p-values adjusted for a false discovery rate of 0.05 using BH adjustment^33^.

## 7. Supplementary Tables

**Supplementary Table 1.** Results of association testing between 26 phenotypes (18 continuous, 8 categorical) with *rs28934602* heterozygosity using REGENIE (v4.1) two-step ridge regression framework to account for relatedness between individuals. Association with quantitative traits were assessed using linear regression and binary traits with logistic regression with age, sex, and age^2^ as fixed-effect covariates. Effect size (β) is reported for continuous phenotypes and odds ratio (OR) for categorical. 95% confidence intervals (CI) were calculated using the Wald method.

| **Phenotype** | **n** | **MAF** | **β [95% CI]** | **OR [95% CI]** | **-log10(q)** |
|---|---|---|---|---|---|
| TyG Index | 898 | 0.02 | 5.9 [2.7, 9.1] |  | 2.1 |
| HbA1C | 440 | 0.03 | 25.5 [10.6, 40.4] |  | 2.0 |
| Glucose - Fasting | 932 | 0.02 | 6.1 [1.8, 10.3] |  | 1.4 |
| eGFR CKD-EPI | 2593 | 0.01 | 12.1 [3.3, 20.8] |  | 1.3 |
| Gout | 3060 | 0.01 | -0.83 [-1.6, -0.026] | 0.44 [0.20, 0.97] | 0.68 |
| Cholesterol - HDL Ratio | 2467 | 0.01 | 0.53 [-0.019, 1.1] |  | 0.60 |
| Creatinine - Serum | 2603 | 0.01 | -45.6 [-94.7, 3.4] |  | 0.60 |
| LDL | 2400 | 0.01 | 0.21 [-0.12, 0.54] |  | 0.18 |
| Triglycerides | 2560 | 0.01 | 0.30 [-0.23, 0.83] |  | 0.16 |
| Height | 2887 | 0.01 | 2.4 [-1.9, 6.7] |  | 0.16 |
| Diabetes - Type 2 | 3019 | 0.01 | 0.4 [-0.34, 1.1] | 1.5 [0.71, 3.1] | 0.16 |
| Cholesterol - Total | 2558 | 0.01 | 0.20 [-0.19, 0.59] |  | 0.16 |
| Triglycerides - HDL Ratio | 2551 | 0.01 | 0.35 [-0.41, 1.1] |  | 0.16 |
| Creatinine - Urine | 1381 | 0.01 | 1.3 [-1.5, 4.0] |  | 0.16 |
| Urate - Urine | 1374 | 0.01 | -0.24 [-0.83, 0.35] |  | 0.15 |
| Hypertension | 278 | 0.03 | 0.51 [-0.78, 1.8] | 1.7 [0.46, 6.1] | 0.15 |
| Chronic Kidney Disease - Inferred (SCR) | 299 | 0.04 | 0.56 [-1.1, 2.2] | 1.8 [0.33, 9.3] | 0.12 |
| Diabetes Type 2 - Inferred (HbA1c) | 299 | 0.04 | -0.35 [-1.4, 0.75] | 0.70 [0.24, 2.1] | 0.12 |
| Blood Pressure - Diastolic | 2484 | 0.01 | -1.1 [-7.9, 5.7] |  | 0.01 |
| Lipid - Disease | 276 | 0.03 | 0.17 [-1.4, 1.7] | 1.2 [0.25, 5.6] | 0.01 |
| Hypertension - Inferred (BP) | 280 | 0.03 | 0.1 [-0.96, 1.2] | 1.1 [0.38, 3.2] | 0.01 |
| Blood Pressure - Systolic | 2485 | 0.01 | 0.75 [-9.8, 11.3] |  | 0.01 |
| BMI | 3015 | 0.01 | -0.12 [-2.4, 2.2] |  | 0.01 |
| HDL | 2552 | 0.01 | 0.00 [-0.12, 0.12] |  | 0.01 |
| Obesity - Inferred (BMI) | 282 | 0.03 | 0.04 [-1.3, 1.4] | 1.0 [0.27, 4.0] | 0.01 |
| Urate - Serum | 2626 | 0.01 | 0.00 [-0.039, 0.039] |  | 0.01 |

**Supplementary Table 2.** Results of Welch’s two sample t-test comparing mean principal component (PC) values between groups with homozygous dominant (HD) and heterozygous (HZ) genotypes at *rs28934602*.

| Principal Component | Eigenvalue | Mean of HD group | Mean of HZ group | t | Degrees of Freedom | p |
|---|---|---|---|---|---|---|
| 1 | 125.26 | 2.12x10<sup>-4</sup> | -1.37x10<sup>-2</sup> | -12.99 | 58.22 | 2.20x10<sup>-16</sup>* |
| 2 | 63.30 | 3.13x10<sup>-4</sup> | -1.96x10<sup>-2</sup> | -7.92 | 49.61 | 2.31x10<sup>-10</sup>* |
| 3 | 43.59 | 2.10x10<sup>-4</sup> | -1.30x10<sup>-2</sup> | -3.82 | 48.84 | 3.77x10<sup>-4</sup>* |
| 4 | 9.63 | -4.65x10<sup>-5</sup> | 2.80x10<sup>-3</sup> | 2.76 | 59.58 | 7.02x10<sup>-3</sup>* |
| 5 | 8.60 | 1.04x10<sup>-4</sup> | -6.50x10<sup>-3</sup> | -2.04 | 48.97 | 0.047* |
| 6 | 8.25 | -1.57x10<sup>-4</sup> | 9.85x10<sup>-3</sup> | 5.39 | 51.09 | 1.79x10<sup>-6</sup>* |
| 7 | 7.24 | -3.12x10<sup>-4</sup> | 1.95x10<sup>-2</sup> | 2.48 | 48.13 | 0.017* |
| 8 | 6.59 | -3.35x10<sup>-4</sup> | 2.09x10<sup>-2</sup> | 3.89 | 48.32 | 3.02x10<sup>-4</sup>* |
| 9 | 5.85 | -2.42x10<sup>-4</sup> | 1.52x10<sup>-2</sup> | 2.01 | 48.15 | 0.050 |
| 10 | 5.06 | -2.47x10<sup>-5</sup> | 1.61x10<sup>-3</sup> | 0.40 | 48.60 | 0.69 |

\*p<0.05

**Supplementary Table 3.** Significant (BH-adjusted p<0.05, |β|≥0.5) results of metabolite associations with *rs28934602* genotype with age, sex, and age^2^ as covariates.

| **Metabolite Name** | **HMDB** | **KEGG** | **PUBCHEM** | **t** | **SE** | **p** | **BH-adjusted p** | **β** |
|---|---|---|---|---|---|---|---|---|
| p-cresol glucuronide* | HMDB0011686 |  | 154035 | 4.52 | 0.21 | 9.36E-06 | 9.36E-06 | 0.95 |
| beta-hydroxyisovaleroylcarnitine |  |  |  | 3.92 | 0.21 | 1.12E-04 | 1.12E-04 | 0.83 |
| phenylacetylcarnitine |  |  | 101724840 | 3.86 | 0.21 | 1.41E-04 | 1.41E-04 | 0.82 |
| beta-hydroxyisovalerate | HMDB0000754 |  | 69362 | 3.65 | 0.21 | 3.13E-04 | 3.13E-04 | 0.77 |
| lithocholate sulfate (1) |  |  | 451489 | 3.58 | 0.23 | 4.18E-04 | 4.18E-04 | 0.82 |
| taurolithocholate 3-sulfate | HMDB0002580 | C03642 | 440071 | 3.31 | 0.24 | 1.08E-03 | 1.08E-03 | 0.78 |
| 1-methylhistidine | HMDB0000001 | C01152 | 92105 | 3.21 | 0.22 | 1.48E-03 | 1.48E-03 | 0.69 |
| 5-methylthioribose** | HMDB0001087 |  | 6419710 | 3.18 | 0.22 | 1.65E-03 | 1.65E-03 | 0.70 |
| dimethylglycine | HMDB0000092 | C03626 | 673 | 3.18 | 0.23 | 1.68E-03 | 1.68E-03 | 0.74 |
| p-cresol sulfate | HMDB0011635 |  | 4615423 | 3.08 | 0.22 | 2.28E-03 | 2.28E-03 | 0.69 |
| phenylacetylglutamine | HMDB0006344 | C04148 | 92258 | 3.07 | 0.21 | 2.41E-03 | 2.41E-03 | 0.65 |
| deoxycholic acid 12-sulfate* |  |  |  | 3.02 | 0.23 | 2.75E-03 | 2.75E-03 | 0.71 |
| 5alpha-androstan-3beta,17beta-diol monosulfate (2) |  |  |  | 3.02 | 0.23 | 2.79E-03 | 2.79E-03 | 0.71 |
| S-allylcysteine | HMDB0034323 |  | 98280 | -2.96 | 0.23 | 3.37E-03 | 3.37E-03 | -0.68 |
| taurocholenate sulfate* |  |  |  | 2.89 | 0.22 | 4.16E-03 | 4.16E-03 | 0.63 |
| androsterone glucuronide | HMDB0002829 | C11135 | 114833 | 2.86 | 0.23 | 4.56E-03 | 4.56E-03 | 0.65 |
| 5alpha-androstan-3alpha,17beta-diol monosulfate (1) |  |  | 121596226, 121596225 | 2.86 | 0.20 | 4.57E-03 | 4.57E-03 | 0.57 |
| 6-hydroxyindole sulfate | HMDB0000682 |  | 122198196 | 2.84 | 0.23 | 4.92E-03 | 4.92E-03 | 0.65 |
| tyramine O-sulfate | HMDB0006409 |  | 153005 | 2.80 | 0.23 | 5.52E-03 | 5.52E-03 | 0.66 |
| phenyllactate (PLA) | HMDB0000779, HMDB0000563 | C05607 | 3848 | 2.79 | 0.23 | 5.67E-03 | 5.67E-03 | 0.64 |
| 3-indoxyl sulfate | HMDB0000682 |  | 10258 | 2.78 | 0.23 | 5.86E-03 | 5.86E-03 | 0.63 |
| aconitate [cis or trans] | HMDB0000958, HMDB000072 | C004174, C02341 | 444212, 643757 | 2.76 | 0.21 | 6.12E-03 | 6.12E-03 | 0.59 |
| N-acetylaspartate (NAA) | HMDB0000812 | C01042 | 65065 | 2.72 | 0.24 | 6.97E-03 | 6.97E-03 | 0.65 |
| L-urobilin | HMDB0240259 | C05793 | 5280818 | 2.71 | 0.23 | 7.23E-03 | 7.23E-03 | 0.63 |
| cysteine-glutathione disulfide | HMDB0000656 | R00900 | 3080690 | 2.67 | 0.22 | 8.01E-03 | 8.01E-03 | 0.58 |
| isocitrate | HMDB0001874 | C00451 | 5318532 | 2.63 | 0.23 | 8.94E-03 | 8.94E-03 | 0.61 |
| carnitine | HMDB0000062 | C00487, C00308 | 288 | 2.63 | 0.23 | 8.96E-03 | 8.96E-03 | 0.62 |
| 2-piperidinone | HMDB0011749 |  | 12665 | -2.59 | 0.24 | 1.01E-02 | 1.01E-02 | -0.61 |
| 1-myristoylglycerol (14:0) | HMDB0011561 | C01885 | 10957631 | 2.47 | 0.23 | 1.42E-02 | 1.42E-02 | 0.58 |
| 21-hydroxypregnenolone disulfate |  |  | 134595 | 2.45 | 0.21 | 1.51E-02 | 1.51E-02 | 0.52 |
| N-acetylisoleucine | HMDB0061684 |  | 306109 | 2.42 | 0.24 | 1.63E-02 | 1.63E-02 | 0.57 |
| glycerophosphoglycerol | HMDB0240316 | C03274 | 54575349 | 2.40 | 0.24 | 1.73E-02 | 1.73E-02 | 0.57 |
| eicosenoylcarnitine (C20:1)* |  |  |  | 2.39 | 0.24 | 1.78E-02 | 1.78E-02 | 0.57 |
| N-acetylproline | HMDB0094701 |  | 322640 | 2.37 | 0.23 | 1.83E-02 | 1.83E-02 | 0.56 |
| taurochenodeoxycholic acid 3-sulfate | HMDB0002486 |  | 52931550 | 2.36 | 0.24 | 1.89E-02 | 1.89E-02 | 0.56 |
| 3-hydroxyoctanoylcarnitine (2) |  |  |  | 2.34 | 0.24 | 2.01E-02 | 2.01E-02 | 0.56 |
| sphinganine | HMDB0000269 | C00836 | 3126 | -2.33 | 0.24 | 2.04E-02 | 2.04E-02 | -0.55 |
| 2-myristoyl-GPC (14:0)* | HMDB0010379 |  | 460604 | -2.32 | 0.23 | 2.09E-02 | 2.09E-02 | -0.54 |
| 1-methyl-5-imidazoleacetate | HMDB04988 |  | 6451814 | 2.32 | 0.22 | 2.10E-02 | 2.10E-02 | 0.52 |
| N-acetylglycine | HMDB0000532 |  | 10972 | 2.32 | 0.23 | 2.14E-02 | 2.14E-02 | 0.52 |
| docosadienoate (22:2n6) | HMDB0061714 | C16533 | 5282807 | 2.28 | 0.24 | 2.33E-02 | 2.33E-02 | 0.54 |
| N-behenoyl-sphingadienine (d18:2/22:0)* |  |  |  | -2.27 | 0.23 | 2.38E-02 | 2.38E-02 | -0.53 |
| homostachydrine* | HMDB0033433 | C08283 | 441447 | -2.27 | 0.23 | 2.42E-02 | 2.42E-02 | -0.52 |
| O-sulfo-tyrosine | HMDB0155722 |  | 514186 | 2.27 | 0.23 | 2.43E-02 | 2.43E-02 | 0.52 |
| 1-stearoyl-2-docosahexaenoyl-GPE (18:0/22:6)* | HMDB0009012 |  | 9546798 | -2.25 | 0.22 | 2.50E-02 | 2.50E-02 | -0.50 |
| N-acetyltyrosine | HMDB0000866 |  | 68310 | 2.24 | 0.24 | 2.58E-02 | 2.58E-02 | 0.54 |
| glycolithocholate sulfate* | HMDB0002639 | C11301 | 72222 | 2.22 | 0.24 | 2.74E-02 | 2.74E-02 | 0.53 |
| gamma-glutamylglutamate | HMDB0011737 | C05282 | 92865 | -2.21 | 0.24 | 2.77E-02 | 2.77E-02 | -0.53 |
| 2-pyrrolidinone | HMDB0002039 |  | 12025 | -2.19 | 0.24 | 2.95E-02 | 2.95E-02 | -0.52 |
| 6-oxopiperidine-2-carboxylate | HMDB0061705 |  | 3014237 | 2.18 | 0.23 | 3.04E-02 | 3.04E-02 | 0.51 |
| 8-methoxykynurenate | HMDB0060426 | C05830 | 76230 | 2.17 | 0.24 | 3.12E-02 | 3.12E-02 | 0.52 |
| myristoleoylcarnitine (C14:1)* | HMDB0240588 |  | 129691961 | 2.16 | 0.24 | 3.15E-02 | 3.15E-02 | 0.51 |
| proline | HMDB0000162, HMDB0003411 | C00148, C000763 | 8988, 145742, 614 | 2.16 | 0.23 | 3.17E-02 | 3.17E-02 | 0.50 |
| N-acetylleucine | HMDB0011756 | C02710 | 70912 | 2.14 | 0.24 | 3.31E-02 | 3.31E-02 | 0.51 |
| 1-arachidonoyl-GPE (20:4n6)* | HMDB0011517 |  | 42607465 | 2.13 | 0.24 | 3.38E-02 | 3.38E-02 | 0.51 |

\* Compound has not been confirmed based on a standard, but we are confident in its identity. (Not Tier 1)
\*\* Compound for which a standard is not available, but we are reasonably confident in its identity or the information provided. (Not Tier 1)

**Supplementary Table 4.** Results of enrichment analysis performed on differentially expressed metabolites (Supplementary Table 3) using MetaboAnalyst (v6.0).

| Metabolic Pathway | Total Metabolites | Expected Hits | Actual Hits | p |
|---|---|---|---|---|
| Phenylacetate Metabolism | 9 | 0.11 | 1 | 0.10 |
| Arginine and Proline Metabolism | 52 | 0.62 | 2 | 0.13 |
| Beta Oxidation of Very Long Chain Fatty Acids | 17 | 0.20 | 1 | 0.19 |
| Betaine Metabolism | 21 | 0.25 | 1 | 0.23 |
| Carnitine Synthesis | 22 | 0.26 | 1 | 0.24 |
| Androstenedione Metabolism | 24 | 0.29 | 1 | 0.25 |
| Oxidation of Branched Chain Fatty Acids | 26 | 0.31 | 1 | 0.27 |
| Mitochondrial Beta-Oxidation of Short Chain Saturated Fatty Acids | 27 | 0.32 | 1 | 0.28 |
| Mitochondrial Beta-Oxidation of Long Chain Saturated Fatty Acids | 28 | 0.34 | 1 | 0.29 |
| Aspartate Metabolism | 35 | 0.42 | 1 | 0.35 |
| Sphingolipid Metabolism | 40 | 0.48 | 1 | 0.39 |
| Methionine Metabolism | 42 | 0.50 | 1 | 0.40 |
| Histidine Metabolism | 42 | 0.50 | 1 | 0.40 |
| Fatty acid Metabolism | 43 | 0.52 | 1 | 0.41 |
| Steroidogenesis | 43 | 0.52 | 1 | 0.41 |
| Glycine and Serine Metabolism | 59 | 0.71 | 1 | 0.52 |
| Bile Acid Biosynthesis | 65 | 0.78 | 1 | 0.56 |
| Arachidonic Acid Metabolism | 67 | 0.80 | 1 | 0.57 |

**Supplementary Table 5.** Results of mediation analysis over 55 significant (q < 0.05, |β| ≥ 0.5) (Supplementary Table 3) and 4 significant (p < 0.05) phenotypes with age, sex, and age^2^ as fixed-effect covariates.

| **Phenotype** | **n** | **Carriers** | **Metabolite Name** | **Indirect Effect** | **Indirect p** | **Direct Effect** | **Direct p** | **Total Effect** | **Total p** | **Proportion Mediated** | **q** | **-log10(q)** |
|---|---|---|---|---|---|---|---|---|---|---|---|---|
| PHEN_BC_TYG | 260 | 19 | beta-hydroxyisovalerate | 0.082 | < 0.001 | -0.155 | 0.124 | -0.073 | 0.4 | -1.11 | < 0.001 | > 3.0 |
| PHEN_BC_TYG | 260 | 19 | 2-myristoyl-GPC (14:0)* | -0.060 | 0.004 | -0.014 | 0.904 | -0.073 | 0.44 | 0.81 | 0.11 | 0.96 |
| PHEN_BC_TYG | 260 | 19 | 2-pyrrolidinone | -0.062 | 0.012 | -0.012 | 0.862 | -0.073 | 0.376 | 0.84 | 0.22 | 0.66 |
| PHEN_BC_TYG | 260 | 19 | N-acetylproline | 0.026 | 0.022 | -0.100 | 0.284 | -0.073 | 0.428 | -0.36 | 0.26 | 0.58 |
| PHEN_BC_TYG | 260 | 19 | N-acetylleucine | 0.038 | 0.024 | -0.111 | 0.182 | -0.073 | 0.394 | -0.52 | 0.26 | 0.58 |
| PHEN_BC_TYG | 260 | 19 | aconitate [cis or trans] | 0.038 | 0.036 | -0.111 | 0.294 | -0.073 | 0.518 | -0.52 | 0.28 | 0.55 |
| PHEN_BC_TYG | 260 | 19 | cysteine-glutathione disulfide | 0.030 | 0.036 | -0.104 | 0.268 | -0.073 | 0.44 | -0.41 | 0.28 | 0.55 |
| PHEN_BC_TYG | 260 | 19 | tyramine O-sulfate | 0.037 | 0.042 | -0.110 | 0.278 | -0.073 | 0.434 | -0.50 | 0.29 | 0.54 |
| PHEN_BC_TYG | 260 | 19 | lithocholate sulfate (1) | 0.040 | 0.094 | -0.113 | 0.24 | -0.073 | 0.438 | -0.54 | 0.30 | 0.52 |
| PHEN_BC_TYG | 260 | 19 | deoxycholic acid 12-sulfate* | 0.056 | 0.078 | -0.129 | 0.09 | -0.073 | 0.414 | -0.76 | 0.30 | 0.52 |
| PHEN_BC_TYG | 260 | 19 | 3-indoxyl sulfate | 0.024 | 0.088 | -0.098 | 0.316 | -0.073 | 0.446 | -0.33 | 0.30 | 0.52 |
| PHEN_BC_TYG | 260 | 19 | 1-myristoylglycerol (14:0) | 0.065 | 0.064 | -0.138 | 0.094 | -0.073 | 0.408 | -0.88 | 0.30 | 0.52 |
| PHEN_BC_TYG | 260 | 19 | N-acetylisoleucine | 0.032 | 0.054 | -0.106 | 0.2 | -0.073 | 0.4 | -0.44 | 0.30 | 0.52 |
| PHEN_BC_TYG | 260 | 19 | glycerophosphoglycerol | 0.038 | 0.058 | -0.112 | 0.25 | -0.073 | 0.402 | -0.52 | 0.30 | 0.52 |
| PHEN_BC_TYG | 260 | 19 | eicosenoylcarnitine (C20:1)* | -0.023 | 0.09 | -0.050 | 0.59 | -0.073 | 0.436 | 0.31 | 0.30 | 0.52 |
| PHEN_BC_TYG | 260 | 19 | proline | 0.045 | 0.086 | -0.118 | 0.196 | -0.073 | 0.452 | -0.61 | 0.30 | 0.52 |
| PHEN_BC_TYG | 260 | 19 | sphinganine | 0.026 | 0.072 | -0.099 | 0.262 | -0.073 | 0.428 | -0.35 | 0.30 | 0.52 |
| PHEN_BC_TYG | 260 | 19 | homostachydrine* | -0.023 | 0.124 | -0.050 | 0.594 | -0.073 | 0.412 | 0.31 | 0.38 | 0.42 |
| PHEN_BC_TYG | 260 | 19 | 5alpha-androstan-3alpha,17beta-diol monosulfate (1) | 0.024 | 0.156 | -0.097 | 0.316 | -0.073 | 0.432 | -0.33 | 0.41 | 0.39 |
| PHEN_BC_TYG | 260 | 19 | 6-hydroxyindole sulfate | 0.020 | 0.154 | -0.093 | 0.286 | -0.073 | 0.366 | -0.27 | 0.41 | 0.39 |
| PHEN_BC_TYG | 260 | 19 | O-sulfo-tyrosine | 0.017 | 0.142 | -0.090 | 0.362 | -0.073 | 0.44 | -0.23 | 0.41 | 0.39 |
| PHEN_BC_TYG | 260 | 19 | beta-hydroxyisovaleroylcarnitine | 0.029 | 0.194 | -0.102 | 0.268 | -0.073 | 0.398 | -0.39 | 0.43 | 0.37 |
| PHEN_BC_TYG | 260 | 19 | docosadienoate (22:2n6) | 0.033 | 0.182 | -0.106 | 0.234 | -0.073 | 0.424 | -0.45 | 0.43 | 0.37 |
| PHEN_BC_TYG | 260 | 19 | p-cresol glucuronide* | 0.036 | 0.178 | -0.109 | 0.3 | -0.073 | 0.442 | -0.49 | 0.43 | 0.37 |
| PHEN_BC_TYG | 260 | 19 | 1-stearoyl-2-docosahexaenoyl-GPE (18:0/22:6)* | 0.027 | 0.192 | -0.101 | 0.296 | -0.073 | 0.406 | -0.37 | 0.43 | 0.37 |
| PHEN_BC_TYG | 260 | 19 | phenyllactate (PLA) | 0.019 | 0.212 | -0.092 | 0.326 | -0.073 | 0.406 | -0.26 | 0.45 | 0.35 |
| PHEN_BC_TYG | 260 | 19 | 1-methylhistidine | 0.026 | 0.236 | -0.099 | 0.264 | -0.073 | 0.408 | -0.35 | 0.48 | 0.32 |
| PHEN_BC_TYG | 260 | 19 | phenylacetylglutamine | 0.017 | 0.252 | -0.091 | 0.364 | -0.073 | 0.432 | -0.24 | 0.50 | 0.31 |
| PHEN_BC_TYG | 260 | 19 | N-acetylaspartate (NAA) | 0.013 | 0.288 | -0.087 | 0.366 | -0.073 | 0.428 | -0.18 | 0.55 | 0.26 |
| PHEN_BC_TYG | 260 | 19 | 2-piperidinone | -0.017 | 0.306 | -0.056 | 0.502 | -0.073 | 0.418 | 0.24 | 0.56 | 0.25 |
| PHEN_BC_TYG | 260 | 19 | 21-hydroxypregnenolone disulfate | -0.014 | 0.35 | -0.059 | 0.514 | -0.073 | 0.396 | 0.20 | 0.62 | 0.21 |
| PHEN_BC_TYG | 260 | 19 | phenylacetylcarnitine | 0.020 | 0.376 | -0.094 | 0.302 | -0.073 | 0.402 | -0.28 | 0.65 | 0.19 |
| PHEN_BC_TYG | 260 | 19 | 6-oxopiperidine-2-carboxylate | 0.012 | 0.388 | -0.085 | 0.3 | -0.073 | 0.358 | -0.16 | 0.65 | 0.19 |
| PHEN_BC_TYG | 260 | 19 | 5alpha-androstan-3beta,17beta-diol monosulfate (2) | 0.011 | 0.414 | -0.085 | 0.302 | -0.073 | 0.386 | -0.15 | 0.67 | 0.17 |
| PHEN_BC_TYG | 260 | 19 | N-acetyltyrosine | 0.008 | 0.434 | -0.081 | 0.368 | -0.073 | 0.432 | -0.11 | 0.68 | 0.17 |
| PHEN_BC_TYG | 260 | 19 | taurocholenate sulfate* | 0.013 | 0.456 | -0.086 | 0.402 | -0.073 | 0.476 | -0.17 | 0.70 | 0.16 |
| PHEN_BC_TYG | 260 | 19 | carnitine | 0.008 | 0.478 | -0.082 | 0.37 | -0.073 | 0.428 | -0.11 | 0.71 | 0.15 |
| PHEN_BC_TYG | 260 | 19 | glycolithocholate sulfate* | 0.008 | 0.496 | -0.081 | 0.394 | -0.073 | 0.424 | -0.11 | 0.72 | 0.14 |
| PHEN_BC_TYG | 260 | 19 | L-urobilin | 0.013 | 0.56 | -0.087 | 0.394 | -0.073 | 0.43 | -0.18 | 0.79 | 0.10 |
| PHEN_BC_TYG | 260 | 19 | 1-arachidonoyl-GPE (20:4n6)* | -0.010 | 0.598 | -0.063 | 0.506 | -0.073 | 0.44 | 0.14 | 0.82 | 0.08 |
| PHEN_BC_TYG | 260 | 19 | androsterone glucuronide | 0.006 | 0.768 | -0.079 | 0.408 | -0.073 | 0.418 | -0.08 | 0.86 | 0.06 |
| PHEN_BC_TYG | 260 | 19 | isocitrate | -0.006 | 0.68 | -0.067 | 0.484 | -0.073 | 0.42 | 0.08 | 0.86 | 0.06 |
| PHEN_BC_TYG | 260 | 19 | taurochenodeoxycholic acid 3-sulfate | -0.003 | 0.768 | -0.071 | 0.436 | -0.073 | 0.408 | 0.04 | 0.86 | 0.06 |
| PHEN_BC_TYG | 260 | 19 | 3-hydroxyoctanoylcarnitine (2) | -0.006 | 0.658 | -0.067 | 0.48 | -0.073 | 0.416 | 0.08 | 0.86 | 0.06 |
| PHEN_BC_TYG | 260 | 19 | 1-methyl-5-imidazoleacetate | 0.004 | 0.758 | -0.077 | 0.414 | -0.073 | 0.426 | -0.05 | 0.86 | 0.06 |
| PHEN_BC_TYG | 260 | 19 | myristoleoylcarnitine (C14:1)* | -0.004 | 0.712 | -0.069 | 0.478 | -0.073 | 0.454 | 0.05 | 0.86 | 0.06 |
| PHEN_BC_TYG | 260 | 19 | S-allylcysteine | -0.007 | 0.69 | -0.066 | 0.466 | -0.073 | 0.438 | 0.09 | 0.86 | 0.06 |
| PHEN_BC_TYG | 260 | 19 | N-behenoyl-sphingadienine (d18:2/22:0)* | 0.005 | 0.742 | -0.079 | 0.446 | -0.073 | 0.452 | -0.07 | 0.86 | 0.06 |
| PHEN_BC_TYG | 260 | 19 | gamma-glutamylglutamate | -0.004 | 0.71 | -0.069 | 0.51 | -0.073 | 0.476 | 0.06 | 0.86 | 0.06 |
| PHEN_BC_TYG | 260 | 19 | 8-methoxykynurenate | 0.004 | 0.794 | -0.078 | 0.426 | -0.073 | 0.442 | -0.06 | 0.87 | 0.06 |
| PHEN_BC_TYG | 260 | 19 | p-cresol sulfate | 0.003 | 0.81 | -0.076 | 0.396 | -0.073 | 0.402 | -0.04 | 0.87 | 0.06 |
| PHEN_BC_TYG | 260 | 19 | N-acetylglycine | -0.001 | 0.84 | -0.073 | 0.442 | -0.073 | 0.42 | 0.01 | 0.89 | 0.05 |
| PHEN_BC_TYG | 260 | 19 | dimethylglycine | 0.000 | 0.94 | -0.074 | 0.43 | -0.073 | 0.426 | 0.00 | 0.98 | 0.01 |
| PHEN_BC_TYG | 260 | 19 | taurolithocholate 3-sulfate | 0.001 | 0.984 | -0.075 | 0.446 | -0.073 | 0.448 | -0.02 | 0.99 | 0.00 |
| PHEN_BC_TYG | 260 | 19 | 5-methylthioribose** | -0.001 | 0.994 | -0.072 | 0.454 | -0.073 | 0.414 | 0.01 | 0.99 | 0.00 |
| PHEN_BC_HBA1C | 260 | 19 | eicosenoylcarnitine (C20:1)* | 2.126 | < 0.001 | -8.801 | 0.012 | -6.675 | 0.024 | -0.32 | < 0.001 | > 3.0 |
| PHEN_BC_HBA1C | 260 | 19 | beta-hydroxyisovaleroylcarnitine | 3.839 | 0.006 | -10.513 | 0.002 | -6.675 | 0.03 | -0.58 | 0.08 | 1.08 |
| PHEN_BC_HBA1C | 260 | 19 | phenylacetylcarnitine | 3.691 | 0.006 | -10.366 | 0 | -6.675 | 0.024 | -0.55 | 0.08 | 1.08 |
| PHEN_BC_HBA1C | 260 | 19 | beta-hydroxyisovalerate | 3.264 | 0.006 | -9.939 | 0 | -6.675 | 0.018 | -0.49 | 0.08 | 1.08 |
| PHEN_BC_HBA1C | 260 | 19 | p-cresol glucuronide* | 3.618 | 0.012 | -10.293 | 0.002 | -6.675 | 0.026 | -0.54 | 0.13 | 0.88 |
| PHEN_BC_HBA1C | 260 | 19 | phenylacetylglutamine | 1.908 | 0.024 | -8.583 | 0.004 | -6.675 | 0.018 | -0.29 | 0.22 | 0.66 |
| PHEN_BC_HBA1C | 260 | 19 | 3-hydroxyoctanoylcarnitine (2) | 2.135 | 0.028 | -8.810 | 0.002 | -6.675 | 0.024 | -0.32 | 0.22 | 0.66 |
| PHEN_BC_HBA1C | 260 | 19 | tyramine O-sulfate | 1.692 | 0.046 | -8.366 | 0.014 | -6.675 | 0.028 | -0.25 | 0.29 | 0.53 |
| PHEN_BC_HBA1C | 260 | 19 | carnitine | 1.376 | 0.048 | -8.051 | 0.012 | -6.675 | 0.032 | -0.21 | 0.29 | 0.53 |
| PHEN_BC_HBA1C | 260 | 19 | deoxycholic acid 12-sulfate* | 2.637 | 0.072 | -9.312 | 0 | -6.675 | 0.034 | -0.40 | 0.40 | 0.40 |
| PHEN_BC_HBA1C | 260 | 19 | phenyllactate (PLA) | -1.578 | 0.088 | -5.096 | 0.104 | -6.675 | 0.024 | 0.24 | 0.40 | 0.39 |
| PHEN_BC_HBA1C | 260 | 19 | aconitate [cis or trans] | 1.515 | 0.086 | -8.190 | 0.006 | -6.675 | 0.03 | -0.23 | 0.40 | 0.39 |
| PHEN_BC_HBA1C | 260 | 19 | proline | 1.449 | 0.11 | -8.124 | 0.004 | -6.675 | 0.036 | -0.22 | 0.47 | 0.33 |
| PHEN_BC_HBA1C | 260 | 19 | lithocholate sulfate (1) | 2.668 | 0.124 | -9.343 | 0.008 | -6.675 | 0.03 | -0.40 | 0.48 | 0.32 |
| PHEN_BC_HBA1C | 260 | 19 | 2-pyrrolidinone | -0.994 | 0.13 | -5.681 | 0.066 | -6.675 | 0.022 | 0.15 | 0.48 | 0.32 |
| PHEN_BC_HBA1C | 260 | 19 | 1-myristoylglycerol (14:0) | 1.303 | 0.146 | -7.978 | 0.018 | -6.675 | 0.03 | -0.20 | 0.50 | 0.30 |
| PHEN_BC_HBA1C | 260 | 19 | 2-myristoyl-GPC (14:0)* | 1.197 | 0.2 | -7.872 | 0.004 | -6.675 | 0.008 | -0.18 | 0.65 | 0.19 |
| PHEN_BC_HBA1C | 260 | 19 | 5-methylthioribose** | -1.565 | 0.292 | -5.109 | 0.156 | -6.675 | 0.018 | 0.23 | 0.80 | 0.10 |
| PHEN_BC_HBA1C | 260 | 19 | glycerophosphoglycerol | 1.165 | 0.272 | -7.840 | 0.014 | -6.675 | 0.026 | -0.17 | 0.80 | 0.10 |
| PHEN_BC_HBA1C | 260 | 19 | N-acetyltyrosine | -0.618 | 0.28 | -6.056 | 0.038 | -6.675 | 0.016 | 0.09 | 0.80 | 0.10 |
| PHEN_BC_HBA1C | 260 | 19 | docosadienoate (22:2n6) | 0.823 | 0.32 | -7.498 | 0.004 | -6.675 | 0.016 | -0.12 | 0.84 | 0.08 |
| PHEN_BC_HBA1C | 260 | 19 | taurocholenate sulfate* | -0.917 | 0.356 | -5.758 | 0.054 | -6.675 | 0.022 | 0.14 | 0.89 | 0.05 |
| PHEN_BC_HBA1C | 260 | 19 | homostachydrine* | -0.691 | 0.372 | -5.983 | 0.04 | -6.675 | 0.016 | 0.10 | 0.89 | 0.05 |
| PHEN_BC_HBA1C | 260 | 19 | 1-stearoyl-2-docosahexaenoyl-GPE (18:0/22:6)* | 0.770 | 0.398 | -7.445 | 0.016 | -6.675 | 0.02 | -0.12 | 0.91 | 0.04 |
| PHEN_BC_HBA1C | 260 | 19 | taurolithocholate 3-sulfate | -0.572 | 0.468 | -6.103 | 0.036 | -6.675 | 0.026 | 0.09 | 0.97 | 0.01 |
| PHEN_BC_HBA1C | 260 | 19 | 1-methylhistidine | -0.028 | 0.904 | -6.647 | 0.038 | -6.675 | 0.02 | 0.00 | 0.97 | 0.01 |
| PHEN_BC_HBA1C | 260 | 19 | dimethylglycine | -0.338 | 0.586 | -6.337 | 0.04 | -6.675 | 0.026 | 0.05 | 0.97 | 0.01 |
| PHEN_BC_HBA1C | 260 | 19 | p-cresol sulfate | 0.457 | 0.568 | -7.132 | 0.024 | -6.675 | 0.024 | -0.07 | 0.97 | 0.01 |
| PHEN_BC_HBA1C | 260 | 19 | 5alpha-androstan-3beta,17beta-diol monosulfate (2) | -0.070 | 0.974 | -6.605 | 0.058 | -6.675 | 0.038 | 0.01 | 0.97 | 0.01 |
| PHEN_BC_HBA1C | 260 | 19 | androsterone glucuronide | -0.279 | 0.662 | -6.395 | 0.052 | -6.675 | 0.024 | 0.04 | 0.97 | 0.01 |
| PHEN_BC_HBA1C | 260 | 19 | 5alpha-androstan-3alpha,17beta-diol monosulfate (1) | 0.140 | 0.884 | -6.815 | 0.024 | -6.675 | 0.018 | -0.02 | 0.97 | 0.01 |
| PHEN_BC_HBA1C | 260 | 19 | 6-hydroxyindole sulfate | -0.014 | 0.972 | -6.661 | 0.044 | -6.675 | 0.03 | 0.00 | 0.97 | 0.01 |
| PHEN_BC_HBA1C | 260 | 19 | 3-indoxyl sulfate | -0.158 | 0.786 | -6.517 | 0.036 | -6.675 | 0.022 | 0.02 | 0.97 | 0.01 |
| PHEN_BC_HBA1C | 260 | 19 | N-acetylaspartate (NAA) | -0.118 | 0.82 | -6.556 | 0.042 | -6.675 | 0.032 | 0.02 | 0.97 | 0.01 |
| PHEN_BC_HBA1C | 260 | 19 | L-urobilin | 0.136 | 0.918 | -6.810 | 0.03 | -6.675 | 0.02 | -0.02 | 0.97 | 0.01 |
| PHEN_BC_HBA1C | 260 | 19 | cysteine-glutathione disulfide | 0.175 | 0.91 | -6.850 | 0.028 | -6.675 | 0.016 | -0.03 | 0.97 | 0.01 |
| PHEN_BC_HBA1C | 260 | 19 | isocitrate | 0.124 | 0.952 | -6.799 | 0.044 | -6.675 | 0.046 | -0.02 | 0.97 | 0.01 |
| PHEN_BC_HBA1C | 260 | 19 | 21-hydroxypregnenolone disulfate | -0.444 | 0.646 | -6.231 | 0.056 | -6.675 | 0.034 | 0.07 | 0.97 | 0.01 |
| PHEN_BC_HBA1C | 260 | 19 | N-acetylisoleucine | 0.114 | 0.774 | -6.789 | 0.026 | -6.675 | 0.026 | -0.02 | 0.97 | 0.01 |
| PHEN_BC_HBA1C | 260 | 19 | N-acetylproline | 0.155 | 0.816 | -6.829 | 0.022 | -6.675 | 0.032 | -0.02 | 0.97 | 0.01 |
| PHEN_BC_HBA1C | 260 | 19 | taurochenodeoxycholic acid 3-sulfate | 0.049 | 0.854 | -6.724 | 0.022 | -6.675 | 0.02 | -0.01 | 0.97 | 0.01 |
| PHEN_BC_HBA1C | 260 | 19 | 1-methyl-5-imidazoleacetate | 0.214 | 0.842 | -6.889 | 0.03 | -6.675 | 0.024 | -0.03 | 0.97 | 0.01 |
| PHEN_BC_HBA1C | 260 | 19 | N-acetylglycine | 0.259 | 0.786 | -6.934 | 0.02 | -6.675 | 0.018 | -0.04 | 0.97 | 0.01 |
| PHEN_BC_HBA1C | 260 | 19 | O-sulfo-tyrosine | 0.298 | 0.746 | -6.973 | 0.022 | -6.675 | 0.022 | -0.04 | 0.97 | 0.01 |
| PHEN_BC_HBA1C | 260 | 19 | glycolithocholate sulfate* | 0.261 | 0.688 | -6.936 | 0.024 | -6.675 | 0.02 | -0.04 | 0.97 | 0.01 |
| PHEN_BC_HBA1C | 260 | 19 | 6-oxopiperidine-2-carboxylate | 0.349 | 0.634 | -7.023 | 0.012 | -6.675 | 0.014 | -0.05 | 0.97 | 0.01 |
| PHEN_BC_HBA1C | 260 | 19 | 8-methoxykynurenate | 0.354 | 0.818 | -7.029 | 0.036 | -6.675 | 0.036 | -0.05 | 0.97 | 0.01 |
| PHEN_BC_HBA1C | 260 | 19 | myristoleoylcarnitine (C14:1)* | 0.022 | 0.972 | -6.696 | 0.02 | -6.675 | 0.014 | 0.00 | 0.97 | 0.01 |
| PHEN_BC_HBA1C | 260 | 19 | N-acetylleucine | 0.240 | 0.822 | -6.915 | 0.012 | -6.675 | 0.012 | -0.04 | 0.97 | 0.01 |
| PHEN_BC_HBA1C | 260 | 19 | 1-arachidonoyl-GPE (20:4n6)* | 0.298 | 0.628 | -6.973 | 0.016 | -6.675 | 0.012 | -0.04 | 0.97 | 0.01 |
| PHEN_BC_HBA1C | 260 | 19 | S-allylcysteine | -0.115 | 0.95 | -6.560 | 0.022 | -6.675 | 0.022 | 0.02 | 0.97 | 0.01 |
| PHEN_BC_HBA1C | 260 | 19 | 2-piperidinone | -0.251 | 0.704 | -6.423 | 0.054 | -6.675 | 0.03 | 0.04 | 0.97 | 0.01 |
| PHEN_BC_HBA1C | 260 | 19 | sphinganine | -0.142 | 0.776 | -6.532 | 0.026 | -6.675 | 0.022 | 0.02 | 0.97 | 0.01 |
| PHEN_BC_HBA1C | 260 | 19 | N-behenoyl-sphingadienine (d18:2/22:0)* | 0.111 | 0.876 | -6.786 | 0.04 | -6.675 | 0.036 | -0.02 | 0.97 | 0.01 |
| PHEN_BC_HBA1C | 260 | 19 | gamma-glutamylglutamate | -0.260 | 0.776 | -6.415 | 0.056 | -6.675 | 0.034 | 0.04 | 0.97 | 0.01 |
| PHEN_BC_GLUC_F | 260 | 19 | beta-hydroxyisovalerate | 0.313 | < 0.001 | -0.106 | 0.83 | 0.207 | 0.644 | 1.51 | < 0.001 | > 3.0 |
| PHEN_BC_GLUC_F | 260 | 19 | p-cresol glucuronide* | 0.531 | < 0.001 | -0.324 | 0.482 | 0.207 | 0.656 | 2.56 | < 0.001 | > 3.0 |
| PHEN_BC_GLUC_F | 260 | 19 | phenylacetylglutamine | 0.258 | 0.002 | -0.050 | 0.936 | 0.207 | 0.61 | 1.24 | 0.04 | 1.44 |
| PHEN_BC_GLUC_F | 260 | 19 | phenylacetylcarnitine | 0.389 | 0.004 | -0.182 | 0.67 | 0.207 | 0.666 | 1.88 | 0.06 | 1.26 |
| PHEN_BC_GLUC_F | 260 | 19 | 2-pyrrolidinone | -0.192 | 0.016 | 0.399 | 0.366 | 0.207 | 0.624 | -0.92 | 0.18 | 0.75 |
| PHEN_BC_GLUC_F | 260 | 19 | aconitate [cis or trans] | 0.168 | 0.028 | 0.040 | 0.944 | 0.207 | 0.62 | 0.81 | 0.24 | 0.63 |
| PHEN_BC_GLUC_F | 260 | 19 | 3-hydroxyoctanoylcarnitine (2) | 0.161 | 0.03 | 0.047 | 0.9 | 0.207 | 0.604 | 0.77 | 0.24 | 0.63 |
| PHEN_BC_GLUC_F | 260 | 19 | beta-hydroxyisovaleroylcarnitine | 0.197 | 0.058 | 0.010 | 0.992 | 0.207 | 0.674 | 0.95 | 0.32 | 0.50 |
| PHEN_BC_GLUC_F | 260 | 19 | lithocholate sulfate (1) | 0.347 | 0.054 | -0.140 | 0.75 | 0.207 | 0.636 | 1.68 | 0.32 | 0.50 |
| PHEN_BC_GLUC_F | 260 | 19 | p-cresol sulfate | 0.137 | 0.058 | 0.070 | 0.874 | 0.207 | 0.652 | 0.66 | 0.32 | 0.50 |
| PHEN_BC_GLUC_F | 260 | 19 | deoxycholic acid 12-sulfate* | 0.385 | 0.064 | -0.177 | 0.638 | 0.207 | 0.64 | 1.85 | 0.32 | 0.49 |
| PHEN_BC_GLUC_F | 260 | 19 | 1-arachidonoyl-GPE (20:4n6)* | -0.114 | 0.106 | 0.322 | 0.452 | 0.207 | 0.604 | -0.55 | 0.45 | 0.35 |
| PHEN_BC_GLUC_F | 260 | 19 | S-allylcysteine | 0.115 | 0.114 | 0.093 | 0.82 | 0.207 | 0.628 | 0.55 | 0.45 | 0.35 |
| PHEN_BC_GLUC_F | 260 | 19 | gamma-glutamylglutamate | 0.172 | 0.098 | 0.035 | 0.992 | 0.207 | 0.696 | 0.83 | 0.45 | 0.35 |
| PHEN_BC_GLUC_F | 260 | 19 | phenyllactate (PLA) | -0.126 | 0.148 | 0.334 | 0.468 | 0.207 | 0.65 | -0.61 | 0.54 | 0.27 |
| PHEN_BC_GLUC_F | 260 | 19 | taurocholenate sulfate* | -0.113 | 0.202 | 0.320 | 0.436 | 0.207 | 0.62 | -0.54 | 0.69 | 0.16 |
| PHEN_BC_GLUC_F | 260 | 19 | N-acetylglycine | 0.083 | 0.22 | 0.125 | 0.814 | 0.207 | 0.7 | 0.40 | 0.71 | 0.15 |
| PHEN_BC_GLUC_F | 260 | 19 | 3-indoxyl sulfate | 0.080 | 0.314 | 0.127 | 0.736 | 0.207 | 0.626 | 0.39 | 0.77 | 0.11 |
| PHEN_BC_GLUC_F | 260 | 19 | cysteine-glutathione disulfide | -0.066 | 0.322 | 0.273 | 0.454 | 0.207 | 0.578 | -0.32 | 0.77 | 0.11 |
| PHEN_BC_GLUC_F | 260 | 19 | carnitine | 0.061 | 0.266 | 0.146 | 0.764 | 0.207 | 0.672 | 0.30 | 0.77 | 0.11 |
| PHEN_BC_GLUC_F | 260 | 19 | 1-myristoylglycerol (14:0) | 0.073 | 0.282 | 0.135 | 0.74 | 0.207 | 0.608 | 0.35 | 0.77 | 0.11 |
| PHEN_BC_GLUC_F | 260 | 19 | N-acetylproline | 0.058 | 0.268 | 0.150 | 0.768 | 0.207 | 0.676 | 0.28 | 0.77 | 0.11 |
| PHEN_BC_GLUC_F | 260 | 19 | proline | 0.067 | 0.298 | 0.140 | 0.744 | 0.207 | 0.65 | 0.32 | 0.77 | 0.11 |
| PHEN_BC_GLUC_F | 260 | 19 | glycolithocholate sulfate* | 0.063 | 0.338 | 0.144 | 0.77 | 0.207 | 0.688 | 0.30 | 0.77 | 0.11 |
| PHEN_BC_GLUC_F | 260 | 19 | 6-hydroxyindole sulfate | 0.074 | 0.384 | 0.133 | 0.704 | 0.207 | 0.622 | 0.36 | 0.84 | 0.07 |
| PHEN_BC_GLUC_F | 260 | 19 | dimethylglycine | -0.040 | 0.528 | 0.247 | 0.586 | 0.207 | 0.642 | -0.19 | 0.91 | 0.04 |
| PHEN_BC_GLUC_F | 260 | 19 | tyramine O-sulfate | 0.064 | 0.438 | 0.143 | 0.758 | 0.207 | 0.632 | 0.31 | 0.91 | 0.04 |
| PHEN_BC_GLUC_F | 260 | 19 | 21-hydroxypregnenolone disulfate | -0.043 | 0.512 | 0.250 | 0.642 | 0.207 | 0.706 | -0.21 | 0.91 | 0.04 |
| PHEN_BC_GLUC_F | 260 | 19 | N-acetylisoleucine | 0.045 | 0.488 | 0.162 | 0.732 | 0.207 | 0.648 | 0.22 | 0.91 | 0.04 |
| PHEN_BC_GLUC_F | 260 | 19 | taurochenodeoxycholic acid 3-sulfate | -0.035 | 0.524 | 0.242 | 0.588 | 0.207 | 0.65 | -0.17 | 0.91 | 0.04 |
| PHEN_BC_GLUC_F | 260 | 19 | N-acetylleucine | 0.048 | 0.456 | 0.160 | 0.718 | 0.207 | 0.638 | 0.23 | 0.91 | 0.04 |
| PHEN_BC_GLUC_F | 260 | 19 | sphinganine | 0.038 | 0.468 | 0.169 | 0.722 | 0.207 | 0.652 | 0.18 | 0.91 | 0.04 |
| PHEN_BC_GLUC_F | 260 | 19 | 1-methylhistidine | -0.017 | 0.77 | 0.225 | 0.638 | 0.207 | 0.672 | -0.08 | 0.94 | 0.03 |
| PHEN_BC_GLUC_F | 260 | 19 | 5-methylthioribose** | -0.045 | 0.724 | 0.253 | 0.55 | 0.207 | 0.642 | -0.22 | 0.94 | 0.03 |
| PHEN_BC_GLUC_F | 260 | 19 | 5alpha-androstan-3beta,17beta-diol monosulfate (2) | -0.024 | 0.746 | 0.231 | 0.634 | 0.207 | 0.604 | -0.12 | 0.94 | 0.03 |
| PHEN_BC_GLUC_F | 260 | 19 | androsterone glucuronide | 0.047 | 0.652 | 0.161 | 0.664 | 0.207 | 0.588 | 0.22 | 0.94 | 0.03 |
| PHEN_BC_GLUC_F | 260 | 19 | 5alpha-androstan-3alpha,17beta-diol monosulfate (1) | 0.021 | 0.746 | 0.187 | 0.712 | 0.207 | 0.686 | 0.10 | 0.94 | 0.03 |
| PHEN_BC_GLUC_F | 260 | 19 | isocitrate | -0.020 | 0.682 | 0.228 | 0.644 | 0.207 | 0.676 | -0.10 | 0.94 | 0.03 |
| PHEN_BC_GLUC_F | 260 | 19 | glycerophosphoglycerol | 0.014 | 0.812 | 0.193 | 0.704 | 0.207 | 0.658 | 0.07 | 0.94 | 0.03 |
| PHEN_BC_GLUC_F | 260 | 19 | 1-methyl-5-imidazoleacetate | 0.023 | 0.816 | 0.184 | 0.642 | 0.207 | 0.624 | 0.11 | 0.94 | 0.03 |
| PHEN_BC_GLUC_F | 260 | 19 | N-acetyltyrosine | -0.018 | 0.608 | 0.226 | 0.568 | 0.207 | 0.614 | -0.09 | 0.94 | 0.03 |
| PHEN_BC_GLUC_F | 260 | 19 | 6-oxopiperidine-2-carboxylate | 0.035 | 0.656 | 0.172 | 0.672 | 0.207 | 0.644 | 0.17 | 0.94 | 0.03 |
| PHEN_BC_GLUC_F | 260 | 19 | 8-methoxykynurenate | 0.047 | 0.754 | 0.160 | 0.676 | 0.207 | 0.618 | 0.23 | 0.94 | 0.03 |
| PHEN_BC_GLUC_F | 260 | 19 | myristoleoylcarnitine (C14:1)* | -0.029 | 0.566 | 0.236 | 0.59 | 0.207 | 0.636 | -0.14 | 0.94 | 0.03 |
| PHEN_BC_GLUC_F | 260 | 19 | 2-myristoyl-GPC (14:0)* | 0.024 | 0.8 | 0.184 | 0.684 | 0.207 | 0.636 | 0.11 | 0.94 | 0.03 |
| PHEN_BC_GLUC_F | 260 | 19 | N-behenoyl-sphingadienine (d18:2/22:0)* | -0.032 | 0.722 | 0.239 | 0.618 | 0.207 | 0.64 | -0.16 | 0.94 | 0.03 |
| PHEN_BC_GLUC_F | 260 | 19 | homostachydrine* | -0.038 | 0.622 | 0.245 | 0.632 | 0.207 | 0.662 | -0.18 | 0.94 | 0.03 |
| PHEN_BC_GLUC_F | 260 | 19 | 1-stearoyl-2-docosahexaenoyl-GPE (18:0/22:6)* | -0.019 | 0.762 | 0.226 | 0.648 | 0.207 | 0.656 | -0.09 | 0.94 | 0.03 |
| PHEN_BC_GLUC_F | 260 | 19 | N-acetylaspartate (NAA) | 0.009 | 0.878 | 0.199 | 0.652 | 0.207 | 0.64 | 0.04 | 0.95 | 0.02 |
| PHEN_BC_GLUC_F | 260 | 19 | L-urobilin | 0.018 | 0.87 | 0.189 | 0.702 | 0.207 | 0.672 | 0.09 | 0.95 | 0.02 |
| PHEN_BC_GLUC_F | 260 | 19 | eicosenoylcarnitine (C20:1)* | 0.008 | 0.844 | 0.200 | 0.678 | 0.207 | 0.664 | 0.04 | 0.95 | 0.02 |
| PHEN_BC_GLUC_F | 260 | 19 | O-sulfo-tyrosine | 0.016 | 0.898 | 0.192 | 0.728 | 0.207 | 0.698 | 0.08 | 0.95 | 0.02 |
| PHEN_BC_GLUC_F | 260 | 19 | taurolithocholate 3-sulfate | 0.009 | 0.978 | 0.199 | 0.648 | 0.207 | 0.64 | 0.04 | 1.00 | 0.00 |
| PHEN_BC_GLUC_F | 260 | 19 | docosadienoate (22:2n6) | 0.002 | 0.97 | 0.206 | 0.626 | 0.207 | 0.61 | 0.01 | 1.00 | 0.00 |
| PHEN_BC_GLUC_F | 260 | 19 | 2-piperidinone | 0.004 | 0.998 | 0.204 | 0.722 | 0.207 | 0.7 | 0.02 | 1.00 | 0.00 |
| PHEN_EGFR_CKDEPI | 260 | 19 | p-cresol sulfate | -3.105 | < 0.001 | 1.251 | 0.75 | -1.854 | 0.812 | 1.67 | < 0.001 | > 3.0 |
| PHEN_EGFR_CKDEPI | 260 | 19 | phenylacetylglutamine | -3.371 | < 0.001 | 1.517 | 0.758 | -1.854 | 0.766 | 1.82 | < 0.001 | > 3.0 |
| PHEN_EGFR_CKDEPI | 260 | 19 | 21-hydroxypregnenolone disulfate | -2.966 | < 0.001 | 1.112 | 0.802 | -1.854 | 0.776 | 1.60 | < 0.001 | > 3.0 |
| PHEN_EGFR_CKDEPI | 260 | 19 | 5-methylthioribose** | -9.250 | 0.002 | 7.396 | 0.04 | -1.854 | 0.82 | 4.99 | 0.03 | 1.56 |
| PHEN_EGFR_CKDEPI | 260 | 19 | taurocholenate sulfate* | -2.246 | 0.006 | 0.392 | 0.916 | -1.854 | 0.742 | 1.21 | 0.06 | 1.26 |
| PHEN_EGFR_CKDEPI | 260 | 19 | phenyllactate (PLA) | -3.707 | 0.006 | 1.853 | 0.7 | -1.854 | 0.774 | 2.00 | 0.06 | 1.26 |
| PHEN_EGFR_CKDEPI | 260 | 19 | beta-hydroxyisovalerate | -2.836 | 0.018 | 0.981 | 0.82 | -1.854 | 0.786 | 1.53 | 0.11 | 0.96 |
| PHEN_EGFR_CKDEPI | 260 | 19 | 1-methylhistidine | -7.621 | 0.014 | 5.766 | 0.108 | -1.854 | 0.792 | 4.11 | 0.11 | 0.96 |
| PHEN_EGFR_CKDEPI | 260 | 19 | 6-hydroxyindole sulfate | -3.721 | 0.018 | 1.866 | 0.72 | -1.854 | 0.81 | 2.01 | 0.11 | 0.96 |
| PHEN_EGFR_CKDEPI | 260 | 19 | 3-indoxyl sulfate | -3.599 | 0.022 | 1.745 | 0.722 | -1.854 | 0.798 | 1.94 | 0.11 | 0.96 |
| PHEN_EGFR_CKDEPI | 260 | 19 | aconitate [cis or trans] | -3.390 | 0.026 | 1.536 | 0.73 | -1.854 | 0.772 | 1.83 | 0.11 | 0.96 |
| PHEN_EGFR_CKDEPI | 260 | 19 | 3-hydroxyoctanoylcarnitine (2) | -2.665 | 0.026 | 0.811 | 0.81 | -1.854 | 0.794 | 1.44 | 0.11 | 0.96 |
| PHEN_EGFR_CKDEPI | 260 | 19 | p-cresol glucuronide* | -4.676 | 0.026 | 2.822 | 0.604 | -1.854 | 0.768 | 2.52 | 0.11 | 0.96 |
| PHEN_EGFR_CKDEPI | 260 | 19 | O-sulfo-tyrosine | -3.470 | 0.032 | 1.616 | 0.762 | -1.854 | 0.774 | 1.87 | 0.13 | 0.90 |
| PHEN_EGFR_CKDEPI | 260 | 19 | N-acetylaspartate (NAA) | -1.641 | 0.04 | -0.213 | 0.962 | -1.854 | 0.79 | 0.88 | 0.14 | 0.84 |
| PHEN_EGFR_CKDEPI | 260 | 19 | carnitine | -1.547 | 0.042 | -0.307 | 0.958 | -1.854 | 0.792 | 0.83 | 0.14 | 0.84 |
| PHEN_EGFR_CKDEPI | 260 | 19 | androsterone glucuronide | -4.658 | 0.05 | 2.803 | 0.576 | -1.854 | 0.814 | 2.51 | 0.14 | 0.84 |
| PHEN_EGFR_CKDEPI | 260 | 19 | myristoleoylcarnitine (C14:1)* | -1.910 | 0.046 | 0.056 | 0.884 | -1.854 | 0.802 | 1.03 | 0.14 | 0.84 |
| PHEN_EGFR_CKDEPI | 260 | 19 | homostachydrine* | 1.706 | 0.05 | -3.561 | 0.6 | -1.854 | 0.812 | -0.92 | 0.14 | 0.84 |
| PHEN_EGFR_CKDEPI | 260 | 19 | N-acetylglycine | -3.579 | 0.074 | 1.724 | 0.632 | -1.854 | 0.762 | 1.93 | 0.20 | 0.69 |
| PHEN_EGFR_CKDEPI | 260 | 19 | 2-piperidinone | -1.323 | 0.08 | -0.531 | 0.982 | -1.854 | 0.746 | 0.71 | 0.21 | 0.68 |
| PHEN_EGFR_CKDEPI | 260 | 19 | N-acetylisoleucine | -1.560 | 0.094 | -0.295 | 0.996 | -1.854 | 0.76 | 0.84 | 0.24 | 0.63 |
| PHEN_EGFR_CKDEPI | 260 | 19 | 1-methyl-5-imidazoleacetate | -4.091 | 0.114 | 2.237 | 0.61 | -1.854 | 0.726 | 2.21 | 0.27 | 0.56 |
| PHEN_EGFR_CKDEPI | 260 | 19 | taurolithocholate 3-sulfate | -1.457 | 0.122 | -0.398 | 0.972 | -1.854 | 0.78 | 0.79 | 0.28 | 0.55 |
| PHEN_EGFR_CKDEPI | 260 | 19 | 5alpha-androstan-3alpha,17beta-diol monosulfate (1) | -1.291 | 0.142 | -0.563 | 0.95 | -1.854 | 0.794 | 0.70 | 0.31 | 0.51 |
| PHEN_EGFR_CKDEPI | 260 | 19 | 6-oxopiperidine-2-carboxylate | -0.805 | 0.196 | -1.049 | 0.886 | -1.854 | 0.764 | 0.43 | 0.41 | 0.38 |
| PHEN_EGFR_CKDEPI | 260 | 19 | dimethylglycine | -2.111 | 0.206 | 0.257 | 0.91 | -1.854 | 0.776 | 1.14 | 0.42 | 0.38 |
| PHEN_EGFR_CKDEPI | 260 | 19 | L-urobilin | -1.950 | 0.228 | 0.095 | 0.926 | -1.854 | 0.746 | 1.05 | 0.44 | 0.35 |
| PHEN_EGFR_CKDEPI | 260 | 19 | gamma-glutamylglutamate | -0.865 | 0.234 | -0.990 | 0.898 | -1.854 | 0.758 | 0.47 | 0.44 | 0.35 |
| PHEN_EGFR_CKDEPI | 260 | 19 | beta-hydroxyisovaleroylcarnitine | 1.012 | 0.264 | -2.866 | 0.626 | -1.854 | 0.75 | -0.55 | 0.48 | 0.32 |
| PHEN_EGFR_CKDEPI | 260 | 19 | deoxycholic acid 12-sulfate* | 0.907 | 0.342 | -2.761 | 0.692 | -1.854 | 0.82 | -0.49 | 0.50 | 0.31 |
| PHEN_EGFR_CKDEPI | 260 | 19 | 5alpha-androstan-3beta,17beta-diol monosulfate (2) | -0.680 | 0.342 | -1.174 | 0.912 | -1.854 | 0.808 | 0.37 | 0.50 | 0.31 |
| PHEN_EGFR_CKDEPI | 260 | 19 | eicosenoylcarnitine (C20:1)* | -0.806 | 0.29 | -1.049 | 0.964 | -1.854 | 0.842 | 0.43 | 0.50 | 0.31 |
| PHEN_EGFR_CKDEPI | 260 | 19 | docosadienoate (22:2n6) | -0.663 | 0.296 | -1.191 | 0.808 | -1.854 | 0.734 | 0.36 | 0.50 | 0.31 |
| PHEN_EGFR_CKDEPI | 260 | 19 | N-acetyltyrosine | -0.590 | 0.34 | -1.265 | 0.908 | -1.854 | 0.802 | 0.32 | 0.50 | 0.31 |
| PHEN_EGFR_CKDEPI | 260 | 19 | glycolithocholate sulfate* | -0.611 | 0.342 | -1.243 | 0.826 | -1.854 | 0.74 | 0.33 | 0.50 | 0.31 |
| PHEN_EGFR_CKDEPI | 260 | 19 | 8-methoxykynurenate | -2.284 | 0.312 | 0.430 | 0.912 | -1.854 | 0.79 | 1.23 | 0.50 | 0.31 |
| PHEN_EGFR_CKDEPI | 260 | 19 | 2-myristoyl-GPC (14:0)* | -0.826 | 0.326 | -1.028 | 0.914 | -1.854 | 0.8 | 0.45 | 0.50 | 0.31 |
| PHEN_EGFR_CKDEPI | 260 | 19 | N-acetylproline | -0.513 | 0.398 | -1.341 | 0.804 | -1.854 | 0.76 | 0.28 | 0.55 | 0.26 |
| PHEN_EGFR_CKDEPI | 260 | 19 | 1-stearoyl-2-docosahexaenoyl-GPE (18:0/22:6)* | 0.626 | 0.392 | -2.481 | 0.72 | -1.854 | 0.826 | -0.34 | 0.55 | 0.26 |
| PHEN_EGFR_CKDEPI | 260 | 19 | proline | -0.503 | 0.45 | -1.351 | 0.846 | -1.854 | 0.786 | 0.27 | 0.60 | 0.22 |
| PHEN_EGFR_CKDEPI | 260 | 19 | taurochenodeoxycholic acid 3-sulfate | -0.744 | 0.48 | -1.110 | 0.95 | -1.854 | 0.836 | 0.40 | 0.62 | 0.21 |
| PHEN_EGFR_CKDEPI | 260 | 19 | N-acetylleucine | -0.542 | 0.482 | -1.313 | 0.92 | -1.854 | 0.84 | 0.29 | 0.62 | 0.21 |
| PHEN_EGFR_CKDEPI | 260 | 19 | N-behenoyl-sphingadienine (d18:2/22:0)* | 0.621 | 0.506 | -2.475 | 0.67 | -1.854 | 0.744 | -0.33 | 0.63 | 0.20 |
| PHEN_EGFR_CKDEPI | 260 | 19 | tyramine O-sulfate | -0.267 | 0.746 | -1.587 | 0.78 | -1.854 | 0.736 | 0.14 | 0.84 | 0.08 |
| PHEN_EGFR_CKDEPI | 260 | 19 | 1-myristoylglycerol (14:0) | 0.169 | 0.722 | -2.023 | 0.758 | -1.854 | 0.77 | -0.09 | 0.84 | 0.08 |
| PHEN_EGFR_CKDEPI | 260 | 19 | glycerophosphoglycerol | -0.431 | 0.746 | -1.423 | 0.892 | -1.854 | 0.844 | 0.23 | 0.84 | 0.08 |
| PHEN_EGFR_CKDEPI | 260 | 19 | 1-arachidonoyl-GPE (20:4n6)* | 0.233 | 0.71 | -2.087 | 0.688 | -1.854 | 0.73 | -0.13 | 0.84 | 0.08 |
| PHEN_EGFR_CKDEPI | 260 | 19 | 2-pyrrolidinone | 0.386 | 0.742 | -2.241 | 0.722 | -1.854 | 0.806 | -0.21 | 0.84 | 0.08 |
| PHEN_EGFR_CKDEPI | 260 | 19 | S-allylcysteine | 0.111 | 0.786 | -1.965 | 0.802 | -1.854 | 0.816 | -0.06 | 0.86 | 0.06 |
| PHEN_EGFR_CKDEPI | 260 | 19 | sphinganine | -0.120 | 0.826 | -1.735 | 0.766 | -1.854 | 0.756 | 0.06 | 0.89 | 0.05 |
| PHEN_EGFR_CKDEPI | 260 | 19 | phenylacetylcarnitine | 0.079 | 0.874 | -1.933 | 0.808 | -1.854 | 0.818 | -0.04 | 0.91 | 0.04 |
| PHEN_EGFR_CKDEPI | 260 | 19 | lithocholate sulfate (1) | 0.054 | 0.866 | -1.908 | 0.714 | -1.854 | 0.74 | -0.03 | 0.91 | 0.04 |
| PHEN_EGFR_CKDEPI | 260 | 19 | cysteine-glutathione disulfide | 0.086 | 0.944 | -1.940 | 0.752 | -1.854 | 0.76 | -0.05 | 0.95 | 0.02 |
| PHEN_EGFR_CKDEPI | 260 | 19 | isocitrate | 0.023 | 0.954 | -1.877 | 0.786 | -1.854 | 0.804 | -0.01 | 0.95 | 0.02 |

